# Ibogaine-Induced Reward Circuit Changes Associated with Reduced Alcohol Consumption

**DOI:** 10.64898/2026.11.30.26369328

**Authors:** Reece Jones, Kenneth Shinozuka, Julia Alexsandra Galiza Soares, Igor D. Bandeira, Jennifer I. Lissemore, Azeezat Azeez, Malvika Sridhar, Andrew D. Geoly, Saron Hunegnaw, John P. Coetzee, Kirsten N. Cherian, Jackob N. Keynan, Ian H. Kratter, Martijn Arns, Maheen M. Adamson, Cammie Rolle, Jason Tucciarone

## Abstract

Alcohol use disorder (AUD) is a leading preventable cause of death, yet treatment options remain limited. Preclinical and clinical evidence suggests that ibogaine, an atypical psychedelic, may reduce alcohol misuse and dependence. In this study, we report the results of a post-hoc secondary analysis of a prior open-label study in which veterans with traumatic brain injury (TBI) received ibogaine treatment, paired with magnesium (to reduce cardiotoxicity). A subset of these veterans (*n* = 15) had AUD. One month following ibogaine administration, these participants showed a significant reduction in the number of alcohol drinking days, which was sustained in those that were followed up at 12 months (*n* = 11). To investigate the neural correlates of improvements in symptoms at one month, we used spectral dynamic causal modeling to measure effective connectivity in a set of brain regions involved in an extended mesocorticolimbic reward and salience circuit, based on resting-state functional magnetic resonance imaging. Immediately after treatment, ibogaine was associated with increases in the excitability of the ventromedial prefrontal cortex and nucleus accumbens (NAcc), indicating an acute shift toward disinhibited reward and prefrontal valuation circuitry. One month post-treatment, the circuit reorganized; the bilateral anterior insula (AI) became more self-inhibited while the drive from the left AI to other brain regions increased, consistent with enduring rebalancing of salience and interoceptive processing. Furthermore, the increased self-inhibition of the left AI at one month was strongly associated with reductions in drinking days. Together, these findings indicate that ibogaine is associated with durable decreases in alcohol use, potentially by remodeling reward and salience circuitry in a time-dependent manner.

## SECTION 1. INTRODUCTION

Alcohol use disorder affects more than 400 million people globally, and health complications associated with alcohol consumption account for approximately 5% of all deaths.^1^ The consequences of addiction to alcohol and other substances extend far beyond individual health, imposing substantial economic burdens through increased healthcare and criminal justice costs, decreased workforce productivity, and elevated incarceration rates.^2–4^ Despite the high burden of alcohol use disorder (AUD), current treatment options are insufficient and relapse remains high. Approved pharmacotherapies such as naltrexone can have low efficacy; according to a meta-analysis of randomized controlled trials, naltrexone decreases drinking days by less than 4%, underscoring the need for new therapies.^5^ More recently, clinical trials have suggested that psychedelics may be effective in treating addiction to drugs of abuse, including alcohol, and other neuropsychiatric conditions.^6–8^ In particular, the atypical psychedelic ibogaine, derived from the Central African *Tabernanthe iboga* shrub root and historically used as a sacrament in ceremonies within the Bwiti religion, has been investigated for the treatment of alcohol, opioid, and cocaine use disorder.^9–17^ While ibogaine’s precise mechanisms remain unclear, recent research has proposed that ibogaine exhibits a ‘matrix pharmacology,’ characterized by modulation of multiple molecular targets (e.g., kappa- and mu-opioid receptors, N-methyl-D-aspartate receptor, serotonin transporter, norepinephrine transporter) and signaling pathways through several different modes of action, but with weak or modest potency at each individual target.^18^ Ibogaine’s matrix pharmacology, together with its enhancement of glial cell line-derived neurotrophic factors (GDNF) and brain-derived neurotrophic factors (BDNF) expression and production in circuits that mediate reward, may play a crucial role in its ability to treat a wide range of conditions, including addiction.^19–21^

Preliminary observational evidence suggests that ibogaine may have therapeutic potential at treating addiction to multiple drugs of abuse. For instance, observational studies have reported 12-month opioid abstinence in approximately 50-75% of participants available for follow-up after a single ibogaine treatment, which can also markedly attenuate acute withdrawal symptoms.^14–16^ The only published double-blind, placebo-controlled trial to date in humans found that a single dose of ibogaine was associated with a 65% decrease in cravings for cocaine 24 weeks later.^11^ In rodents, one intraperitoneal administration of ibogaine or its analogs, such as 18-methoxycoronaridine, can significantly reduce ethanol intake.^19,22,23^ However, evidence that ibogaine can treat AUD is limited. One observational, open-label study showed that 47% of U.S. Special Operations Forces (SOF) veterans no longer met the criteria for risky drinking six months after a single dose of ibogaine and another psychedelic, 5-methoxy-N,N-dimethyltryptamine (5-MeO-DMT).^10^ While these studies hold significant promise, there is an urgent need for further research on ibogaine in people with AUD.

A recent prospective, open-label study by our group provided preliminary evidence that a single dose of ibogaine, prophylactically paired with magnesium to mitigate cardiotoxicity, was associated with large improvements in symptoms of post-traumatic stress disorder, depression, and anxiety in a sample of 30 SOF veterans with traumatic brain injuries (TBI).^24^ Veterans, particularly those with histories of combat exposure and TBI, have at least a 25% greater risk for developing AUD.^25^ Indeed, a subset of the participants in the study (*n* = 15) satisfied the Diagnostic and Statistical Manual of Mental Disorders (DSM-5) criteria for AUD. We hypothesized that ibogaine treatment would reduce the total number of drinking days one month after treatment in this subgroup and lead to functional changes in brain networks implicated in habitual and compulsive substance use.

Koob & Volkow’s (2016) three-stage neurocircuitry model of addiction provides a unifying rationale for examining the neural effects of ibogaine in AUD.^26^ In this model, addiction emerges from dysregulation across three functional domains—reward or intoxication, negative emotion, and anticipation—instantiated in three major circuits: the basal ganglia (containing the NAcc), the extended amygdala, and the prefrontal cortex–insula–allocortex network. Guided by this framework, we used resting-state functional magnetic resonance imaging (fMRI) data from the same veterans to characterize the effects of ibogaine on an extended mesocorticolimbic reward and salience circuit implicated in AUD. Specifically, we examined the nucleus accumbens (NAcc), amygdala, hippocampus, anterior insula (AI), and ventromedial prefrontal cortex (vmPFC).^26^ In this tripartite behavioral model, the NAcc anchors the binge/intoxication stage, where mesolimbic dopamine release mediates the acute reinforcing effects of alcohol and the attribution of incentive salience to alcohol-associated cues. The amygdala defines the withdrawal/negative-affect stage: recruitment of corticotropin-releasing factor, dynorphin, and norepinephrine within this region generates the negative emotional states that drive substance use through negative reinforcement. The vmPFC, AI, and hippocampus together mediate the preoccupation or anticipation stage, by providing top-down control over addictive behaviors, integrating interoceptive signals into the conscious experience of craving, and encoding associative memories between drug and context. More specifically, we hypothesized that, both immediately-post (3-4 days after ibogaine) and one month-post ibogaine, there would be significant increases in effective connectivity (EC) from the vmPFC to subcortical areas, indicating greater top-down control; decreases in EC from the AI to other regions, reflecting reduced assignment of salience to alcohol; and finally, decreases in EC from the amygdala to other regions, corresponding to diminished threat-based processing and negative affect, relative to baseline.

## SECTION 2. METHODS

### SECTION 2.1. Study design

This report describes a *post hoc* secondary analysis of neuroimaging data acquired during a previous prospective, open-label observational study of SOF veterans with a history of TBI. All participants provided written informed consent before participation. The parent study was registered on ClinicalTrials.gov (NCT04313712). The study design, recruitment procedures, and primary clinical outcomes have been described in detail previously^24^; see **Supplementary Methods 1 and 2** for more details. In brief, 30 male SOF veterans received ibogaine treatment (mean dose: 12.1 ± 1.2 mg/kg) paired with magnesium at Ambio Life Sciences, a treatment facility in Mexico; demographics of participants are shown in **Table 1**. Participants traveled to Stanford at baseline, immediately-post treatment, and one month-post treatment for clinical, neuropsychological, and neuroimaging assessments. Participants also completed follow-up clinical assessments at 3, 6, 9, and 12 months.

**Table 1.** Characteristics of participants with and without AUD. *Anxiety disorder includes generalized anxiety disorder, panic disorder, and/or social anxiety disorder. Abbreviations: CAPS-5, Clinician-Administered PTSD Scale for DSM-5; MADRS, Montgomery-Asberg Depression Rating Scale; MINI, Mini International Neuropsychiatric Interview; HAM-A, Hamilton Anxiety Rating Scale; TBI, traumatic brain injury; WHODAS 2.0, World Health Organization Disability Assessment Schedule 2.0.

|  | **AUD (n = 15)** | **Non-AUD (n = 15)** |
|---|---|---|
| **Demographics** |  |  |
| Age, years | 42.6 (7.3) | 47.1 (7.1) |
| Male sex | 15 (100%) | 15 (100%) |
| **Race** |  |  |
| White | 12 (80.0%) | 14 (93.3%) |
| More than one race | 2 (13.3%) | 1 (6.7%) |
| Other | 1 (6.7%) | 0 (0.0%) |
| **Ethnicity** |  |  |
| Hispanic or Latino | 1 (6.7%) | 0 (0.0%) |
| **Clinical and functional measures** |  |  |
| IQ estimate (WASI-II FSIQ-2) | 113.4 (10.7) | 114.7 (10.1) |
| MADRS total score | 24.7 (8.7) | 26.3 (9.1) |
| HAM-A total score | 21.0 (8.4) | 20.6 (8.8) |
| CAPS-5 total score | 32.1 (13.3) | 31.3 (12.2) |
| WHODAS 2.0 total score | 28.6 (15.9) | 30.0 (12.2) |
| Past suicidal ideation | 11 (73.3%) | 8 (53.3%) |
| Past suicide attempt | 3 (20.0%) | 4 (26.7%) |
| **Psychiatric comorbidities according to MINI DSM-5** |  |  |
| Posttraumatic Stress Disorder | 10 (66.7%) | 13 (86.7%) |
| Anxiety Disorder* | 7 (46.7%) | 7 (46.7%) |
| Major Depressive Disorder | 6 (40.0%) | 9 (60.0%) |
| Other Substance Use Disorder | 6 (40.0%) | 0 (0.0%) |
| **Combat exposure and TBI history** |  |  |
| **Combat Exposure Scale total score** | 28.0 (6.1) | 31.2 (3.7) |
| **Number of TBIs<sup>a</sup>** | 50.1 (68.6) | 26.2 (23.3) |
| **Number of combat deployments** | 4.9 (3.0) | 6.5 (3.1) |
| **TBI severity** |  |  |
| **Mild** | 14 (93.3%) | 14 (93.3%) |
| **Moderate** | 1 (6.7%) | 0 (0.0%) |
| **Moderately severe** | 0 (0.0%) | 1 (6.7%) |

AUD status was determined at baseline using the alcohol use disorder module of the Mini-International Neuropsychiatric Interview (MINI), based on current DSM-5 criteria.^27^ Fifteen participants met criteria for AUD (mean age = 42.6 ± 7.3 years), and 15 did not (mean age = 47.1 ± 7.1 years). The two groups did not differ significantly in age (*p* = 0.10). A total of 14 participants had both AUD and usable functional neuroimaging data. Our analysis of reduction in drinking days therefore used data from *n* = 15 participants, whereas our EC and EEG analyses used data from *n* = 14 participants.

### SECTION 2.2. Measurement of alcohol use and statistical analysis for change in drinking days

The clinician-administered Addiction Severity Index–Lite (ASI-Lite) assessed drinking days at baseline (BL) and 1, 3, 6, 9, and 12 months post-treatment. (Participants with incomplete follow-up were retained, assuming data were missing at random.) Changes from BL to 1M were assessed using paired t-tests. Longitudinal changes were analyzed using a binomial generalized linear mixed model (GLMM) with a logit link, modeling drinking days as successes out of 30 days. The model included time as a categorical fixed effect (BL as reference), participant-level random intercepts, and an observation-level random effect to account for overdispersion (variance = 2.13, *p* = 0.003).^28^ The overall effect of time was assessed with an *F-*test, and comparisons with BL were reported as odds ratios (ORs) with Wald 95% confidence intervals (CIs). Follow-up visits were not compared with one another because of differences in participants assessed and small sample sizes. To assess differences between participants with and without AUD, the GLMM was extended to include group and the group × time interaction.

Exploratory and sensitivity analyses included Wilcoxon signed-rank tests for changes in days of drinking to the point of intoxication from BL to 1M; paired t-tests for changes in drinking days among baseline drinkers with or without an AUD diagnosis (BL to 1M); and Spearman correlations between changes in drinking days and MADRS and CAPS-5 scores from BL to 1M among participants with AUD. Analyses were conducted in IBM SPSS Statistics, version 31, with two-sided significance set at p < 0.05. Descriptive statistics reflect observed values.

### SECTION 2.3. fMRI Data Acquisition and Preprocessing

Details of the fMRI acquisition and preprocessing were reported previously^29^ and are summarized in **Supplementary Methods 3**. fMRI data were acquired at three timepoints: BL (*n* = 28 total; *n* = 14 with AUD, *n* = 14 without AUD), IP (*n* = 27 total; *n* = 13 with AUD, *n* = 14 without AUD), and 1M (*n* = 25 total; *n* = 11 with AUD, *n* = 14 without AUD). Data were missing from some participants because of failure to meet MRI safety criteria or logistical issues. Head motion, quantified as framewise displacement (FD), did not differ across timepoints or between groups (**Supplementary Methods 3**).

### SECTION 2.4. ROI Selection

The six regions of interest (ROIs) for EC analysis constituted an extended mesocorticolimbic reward and salience circuit implicated in AUD: bilateral NAcc, bilateral amygdala, bilateral hippocampus, bilateral vmPFC, and the left and right AI separately.^26,30–33^ Bilateral structures were modelled as single bilateral nodes, with the exception of the anterior insula, which was modelled as separate left and right nodes due to evidence that the two hemispheres make distinct contributions to interoceptive and autonomic processing.^34,35^

Anatomical masks were derived from the Harvard-Oxford subcortical and cortical structural atlases. This atlas has been used in prior alcohol-related neuroimaging studies examining the same ROIs.^36–38^ Within each anatomical mask, ROIs were further constrained to an 8 mm-radius sphere centred on an atlas-derived centroid, adjusted to target AUD-relevant subregions (dorsal anterior insula for salience processing; dorsal vmPFC encompassing subgenual and perigenual anterior cingulate for top-down regulation). Sphere coordinates are given in **Supplementary Table 1**.

### SECTION 2.5. Spectral DCM Analysis

The Spectral Dynamic Causal Modeling (spDCM) analyses, as well as all Parametric Empirical Bayes (PEB) analyses, were performed using SPM 25 (revision 25.01.02: https://www.fil.ion.ucl.ac.uk/spm/software/).^39,40^ Unlike DCM for task-based fMRI, spDCM fits the observed cross-spectral density among regional time series rather than the time series themselves, using a deterministic generative model of coupled neuronal fluctuations with power-law endogenous spectra. Model inversion therefore recovers the ECamong latent neuronal states that best explains the functional connectivity observed in the hemodynamic data.^40^ This analysis provides measures of causal interactions between regions, as well as the amplitude of endogenous neuronal fluctuations within each region.^39^

A single fully connected model was specified and inverted for each session, comprising all 36 EC parameters among the six nodes: 30 extrinsic between-region connections and 6 intrinsic self-connections. We specified a single full model per session and deferred all model comparison to the group level, following current recommendations for DCM analysis.^41^ All 36 EC parameters were carried to the second level.

The inverted session-level DCMs were then taken to the group level using parametric empirical Bayes (PEB): a hierarchical Bayesian framework in which individual DCM posteriors constitute the first level and a general linear model over ECparameters constitutes the second.^41^ PEB propagates the full posterior density, including parameter covariance, from the first to the second level. This allows sessions with more precise parameter estimates to contribute more strongly to the group result.

Four PEB models were estimated. Each design matrix included one indicator regressor per participant in place of a single group-mean column, so that effects of time were estimated within-subject. Separate models tested the effect of time in the AUD group and the non-AUD group, contrasting IP and 1M against BL. A drinking-covariate model, restricted to the BL and 1M sessions of the 11 AUD participants with complete fMRI data at both timepoints, tested the interaction of time with a mean-centred drinking reduction score (drinking days in the prior 30 at BL minus 1M, such that positive values denote improvement). A combined model in both AUD and non-AUD participants tested the group-average effect of time and its interaction with a centred group regressor (AUD = +0.5, non-AUD = −0.5); a main effect of group is not estimable, being collinear with the subject-specific effects.

Because participant-specific effects absorb time-invariant between-participant variance, including age, demographic covariates were not modelled separately. Between-subject random effects were modelled with a single precision component shared across all connectivity parameters.^42^ This setting was held constant across all four models.

Each estimated PEB was then submitted to automatic Bayesian model reduction (BMR), an efficient greedy search over reduced models in which combinations of second-level parameters are switched off, with the evidence for each reduced model computed analytically from the full model’s posterior.^42^ The parameters of the models retained by this search were then combined using Bayesian model averaging (BMA), weighting each model’s parameter estimates by its posterior probability. Connections were considered to show strong evidence where the posterior probability of being present exceeded 0.95. The IP→1M comparison was evaluated post hoc as a linear contrast (β_1M_ − β_IP_) of the BMA posterior, with its posterior probability computed from the variances of both effects and their covariance.

Predictive validity of the drinking-covariate model was assessed by leave-one-out cross-validation.^43^ Each participant’s BL→1M change in all 36 connectivity parameters was first summarized by a within-participant PEB estimated from that participant’s own two sessions alone. At each of 11 folds, one participant was withheld and the full pipeline was repeated in the ten remaining participants. The drinking reduction score was re-centered on the training participants, the drinking-covariate PEB and BMR were re-estimated from their 20 sessions, and the connections showing strong evidence for the interaction (Pp>0.95) in that fold were carried forward as predictors. Selecting connections within each fold, rather than adopting those identified in the full sample, ensures that the withheld participant contributed neither to the estimation of the effect nor to the choice of connections used to predict them. In each fold, the withheld participant’s reduction in drinking days was predicted based on their own connectivity change, as estimated in the original (full) model, and the relationship estimated between drinking days and connectivity changes in the training participants. After all folds, prediction accuracy was quantified as the Pearson correlation between predicted and observed reductions in drinking days. This was tested one-tailed, as only a positive correlation indicates successful prediction. As a benchmark, each withheld participant’s reduction in drinking days was also predicted by an intercept-only model, which ignored connectivity and used as its prediction the mean reduction in drinking days of the 10 training participants in that fold. Accuracy was compared using mean absolute error.

### SECTION 2.6. EEG analysis

Resting-state, 64-channel electroencephalography (EEG) was also acquired from participants at BL,IP, and 1M (*n* = 30 total; *n* = 15 with AUD, *n* = 15 without AUD). EEG data from 1M was not analysed in this study. Details of the acquisition and preprocessing were reported previously^43^ and are provided in **Supplementary Methods 4.** While the fMRI analyses in this study are primary, all EEG analyses are considered exploratory. In participants with AUD, Spearman’s correlations were performed between reductions in alcohol use at 1M and sensor-space changes in theta, alpha, beta, and gamma power, as well as peak alpha frequency and Lempel-Ziv complexity, at IP. Prior work from our group showed that ibogaine was associated with significant changes in each of these EEG measures at IP.^43^ Correction for multiple comparisons was not performed due to the exploratory, hypothesis-generating nature of these analyses. Further EEG analysis details are given in **Supplementary Methods 4.** DCMs were not fit to the EEG data because multiple ROIs are subcortical, which are difficult to estimate accurately with 64-channel scalp EEG.^44,45^

## SECTION 3. RESULTS

### SECTION 3.1. Ibogaine is associated with a durable reduction in drinking days

After ibogaine treatment, drinking remained significantly below baseline at every follow up assessment through 12 months (**Figure 1**). At BL, participants with AUD reported a mean of 12.5 ± 10.9 drinking days in the preceding 30 days (median 15, IQR 0.5 to 22.5), and 4 of 15 (27%) reported no drinking, despite meeting the criteria for AUD. (AUD diagnosis is based on alcohol use over a 12-month period). At 1M, mean drinking days fell to 1.9 ± 2.3 in the AUD cohort (median 1, IQR 0 to 3.5; *t*_14_ = 4.17, *p* < 0.001). Seven of 15 participants with AUD (47%) reported no drinking at this assessment. Among the 11 participants with AUD who reported alcohol consumption at BL, the mean number of drinking days fell from 17.1 at BL to 2.5 at 1M (*t*_10_ = 5.70, p < 0.001). There was no significant effect of ibogaine on drinking days at 1M in the non-AUD cohort (*t*_14_ = 1.32, *p* = 0.21), but drinking days did significantly decrease at 1M in the entire cohort (*t*_29_ = 3.79, *p* < 0.001).

**Figure 1.**
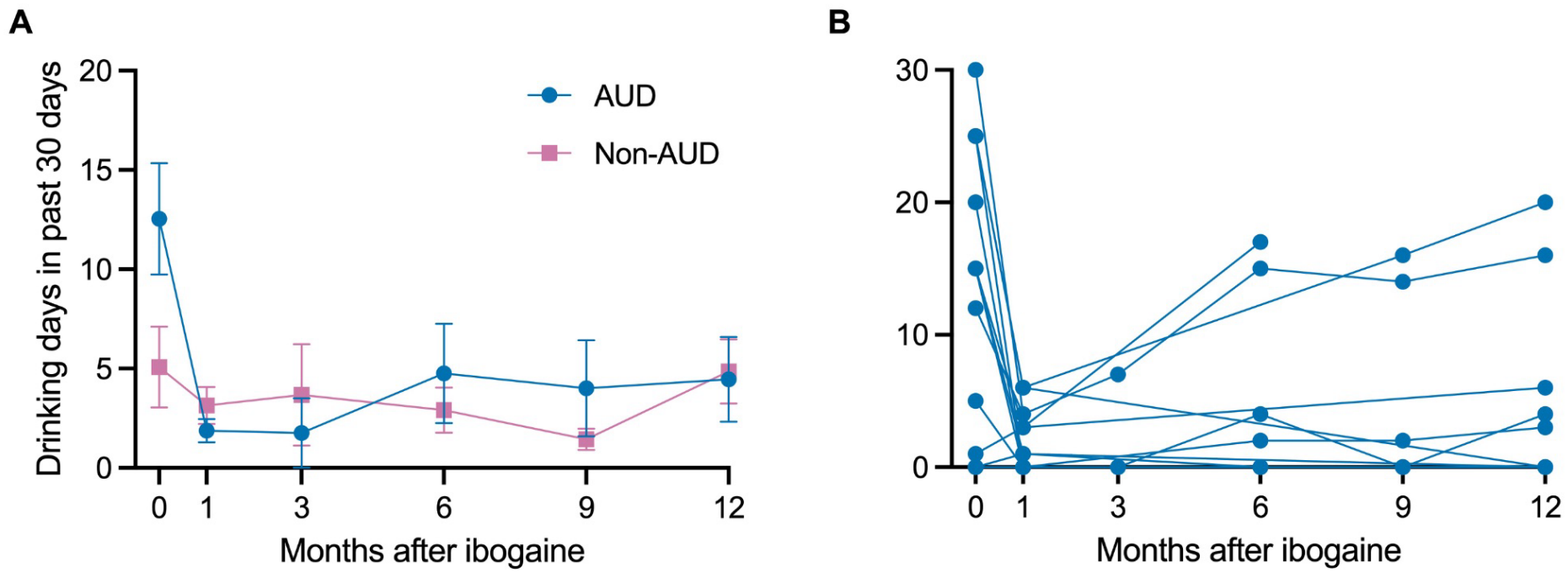
Ibogaine is associated with a durable decrease in alcohol use. (A) *N* = 15 participants in the study met the diagnostic criteria for AUD and *N* = 15 did not. Among participants with AUD, the number of drinking days reported in the last month significantly decreased one month after ibogaine treatment and continued to be significantly lower at follow-up time points, relative to baseline. At 3, 6, 9, and 12-month follow-up, *N* = 4, 8, 8, and 11 participants with AUD and *N* = 6, 11, 9, and 14 without AUD reported the number of drinking days in the last month, respectively. Values are mean ± SEM; (B) Individual trajectories of participants with AUD; lines connect each participant’s available assessments.

In the binomial GLMM, time was significantly associated with drinking days (*F*_5,55_ = 5.88, *p* < 0.001). Relative to baseline, the odds of a drinking day in the past 30 days were lower at 1M (OR 0.053, 95% CI 0.014 to 0.205, p < 0.001) and remained lower at each subsequent assessment. Mean drinking days at later assessments ranged from 1.8 to 4.8, compared with 1.9 at 1 month and 12.5 at baseline, although the number and composition of participants assessed varied across visits. When evaluating participants with and without AUD, the number of drinking days varied differently between the groups over time (time × group interaction, *F*_5,119_ = 4.03, p = 0.002).

In exploratory analyses, participants with AUD reported drinking to the point of intoxication on an average of 4.3 days at BL and 0.3 days at 1M (Wilcoxon signed-rank test, *p* = 0.011). Reduction in the number of drinking days from BL to 1M in participants with AUD did not show a statistically significant correlation with changes in MADRS scores (Spearman’s ρ = 0.13, *p* = 0.63) or CAPS-5 scores (ρ = 0.02, *p* = 0.95) over the same period.

### SECTION 3.2. Ibogaine differentially reconfigures an extended mesocorticolimbic reward and salience circuit in the short and long term

Next, we examined how ibogaine affects a neural circuit that is associated with the symptoms of AUD. From BL to IP, participants with AUD exhibited a reduction in EC from NAcc to amygdala and left AI, higher local excitability (i.e., decreased self-inhibition) of the NAcc and vmPFC, and an increase in EC from vmPFC to right AI (**Figure 2**; statistics reported in **Table 2**). Participants who were not diagnosed with AUD showed opposite changes along certain edges at IP: EC from the NAcc to the amygdala increased, while the local excitability of the NAcc and vmPFC decreased (**Supplementary Figure 1**; statistics reported in **Supplementary Table 2**). Meanwhile, in participants without AUD, EC from the NAcc to the hippocampus was elevated, EC from the vmPFC to the left AI was lowered, and the local excitability of the amygdala also decreased at IP. Changes in EC at IP from the vmPFC to the left and right AI, as well as changes in the local excitability of the NAcc, vmPFC, and left AI, were significantly greater for AUD than non-AUD participants (**Supplementary Table 3**). However, changes in EC from the NAcc to the amygdala were significantly lower for AUD than non-AUD participants. In the entire cohort, EC from the vmPFC to the amygdala was reduced (**Supplementary Figure 2**; statistics reported in **Supplementary Table 4**).

**Figure 2.**
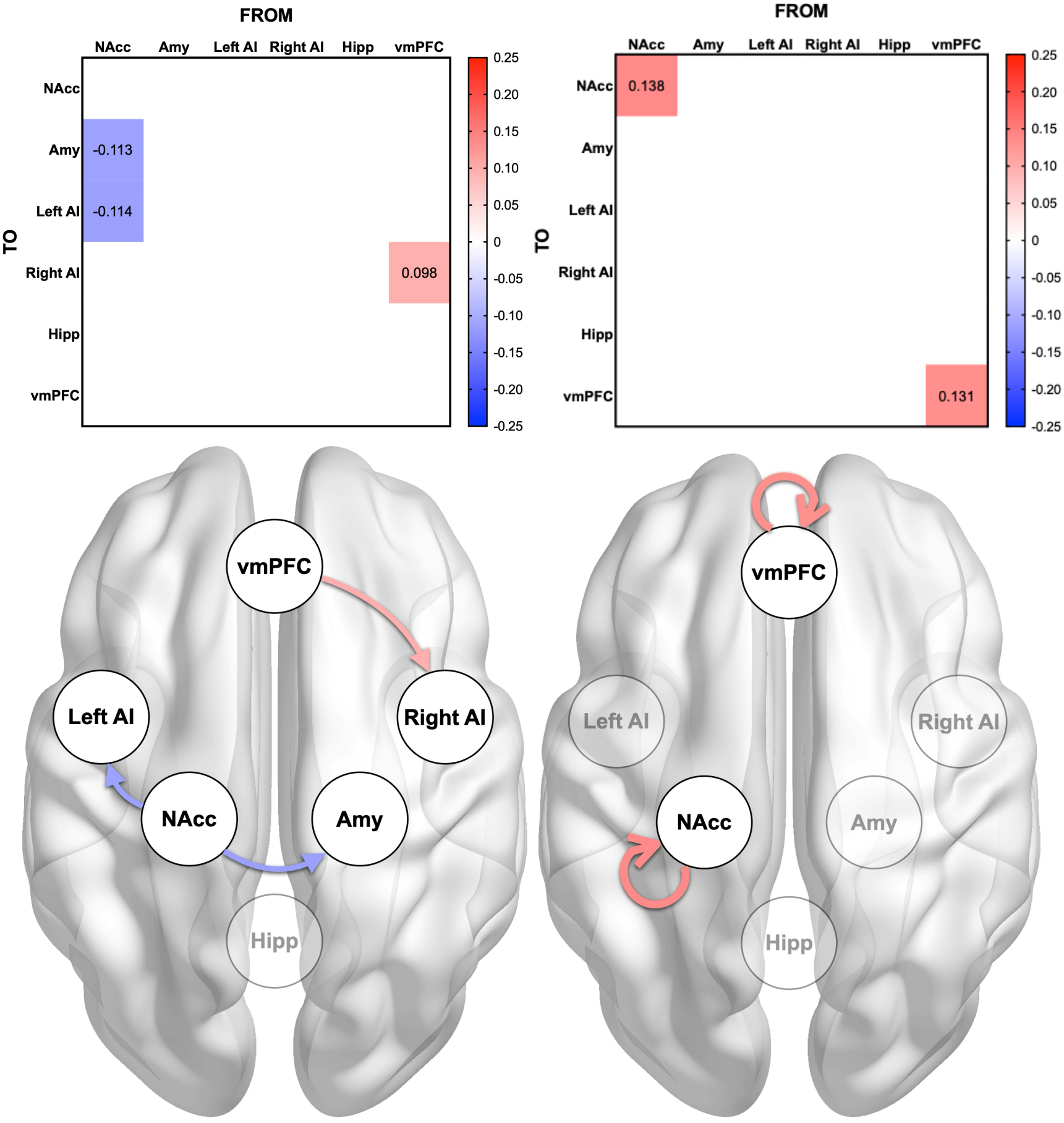
In the short term, ibogaine is associated with increases in the local excitability of reward and anticipation circuitry, as well as decreases in efferent connectivity from reward circuits. EC changes were derived from a single-level PEB analysis of spectral DCM parameters. *N* = 14 and *N* = 13 participants with AUD had resting-state fMRI scans at BL and IP, respectively. Only connections reaching posterior probability Pp > 0.95 at IP are shown. In the heatmaps (top row), cell color encodes the posterior expected value (Ep) of each EC parameter. Between-region (off-diagonal) Ep and self-connection (diagonal) Ep are shown in two separate columns because they are on different scales. Off-diagonal Ep values are in Hz; that is, for every 0.1 increase in Ep, the rate at which the source region drives the target region increases by 0.1 Hz. On the other hand, diagonal Ep values are log-scaled multipliers of each region’s default self-inhibition rate. The sign of the self-connection parameters was flipped so that their interpretation would be the same as that of the between-region parameters. Positive values (red) indicate increased excitatory drive (off-diagonal) or reduced self-inhibition (diagonal); negative values (blue) indicate the opposite. The bottom row displays the EC parameters projected onto the surface of the brain, with thickness and color of connections corresponding to the magnitude and sign of Ep values. At the IP timepoint, ibogaine was associated with significant decreases in the EC from the NAcc to the amygdala and from the NAcc to the left AI. Meanwhile, EC from the vmPFC to the right AI increased, as did the self-connectivity of the NAcc and vmPFC.

**Table 2.** ECchanges from BL to IP in participants with AUD. Significant connections (Pp > 0.95) identified by single-level PEB analysis of spectral DCM parameters. *N* = 14 and *N* = 13 participants with AUD had resting-state fMRI scans at BL and IP, respectively. Ep values are in Hz for between-region connections and in log-scale Hz for self-connections , where positive Ep indicates reduced self-inhibition (greater excitability) and negative Ep indicates increased self-inhibition (lower excitability).

| **From** | **To** | **Ep** | **95% CI** | **Pp** | **Direction** |
|---|---|---|---|---|---|
| NAcc | NAcc | 0.1375 | [0.0385, 0.2364] | >0.999 | LESS self-inh (self-inh ×0.87) |
| NAcc | Amygdala | -0.1132 | [−0.2072, −0.0191] | >0.999 | DECREASE |
| NAcc | Left AI | −0.1140 | [−0.1906, −0.0374] | >0.999 | DECREASE |
| vmPFC | Right AI | 0.0976 | [0.0076, 0.1877] | >0.999 | INCREASE |
| vmPFC | vmPFC | 0.1311 | [0.0318, 0.2303] | >0.999 | LESS self-inh (self-inh ×0.88) |

In participants with AUD, reduced EC from the NAcc to the left AI was the only change at IP that persisted at one month. Additional changes emerged at one month but were not observed immediately after treatment (**Figure 3**; statistics reported in **Table 3**). These included reductions in EC from the nACC and the hippocampus to the right AI, as well as increases from the hippocampus to the NAcc. The local excitability of the left and right AI were both lowered. Like those with AUD, participants without AUD exhibited a reduction in EC from the NAcc to the right AI and in the local excitability of the left AI at 1M (**Supplementary Figure 3**; statistics reported in **Supplementary Table 5**). For these participants, increases in EC from the NAcc to the amygdala were sustained from IP to 1M. The local excitability of the vmPFC reversed, increasing at 1M. EC from the hippocampus to the left AI rose. Changes in EC at 1M from the hippocampus to the left and right AI were significantly lower for AUD than non-AUD participants (**Supplementary Table 6**). In the entire cohort, EC from the NAcc to the left and right AI was reduced, while the local excitability of the left and right AI decreased (**Supplementary Figure 4**; statistics reported in **Supplementary Table 7**).

**Figure 3.**
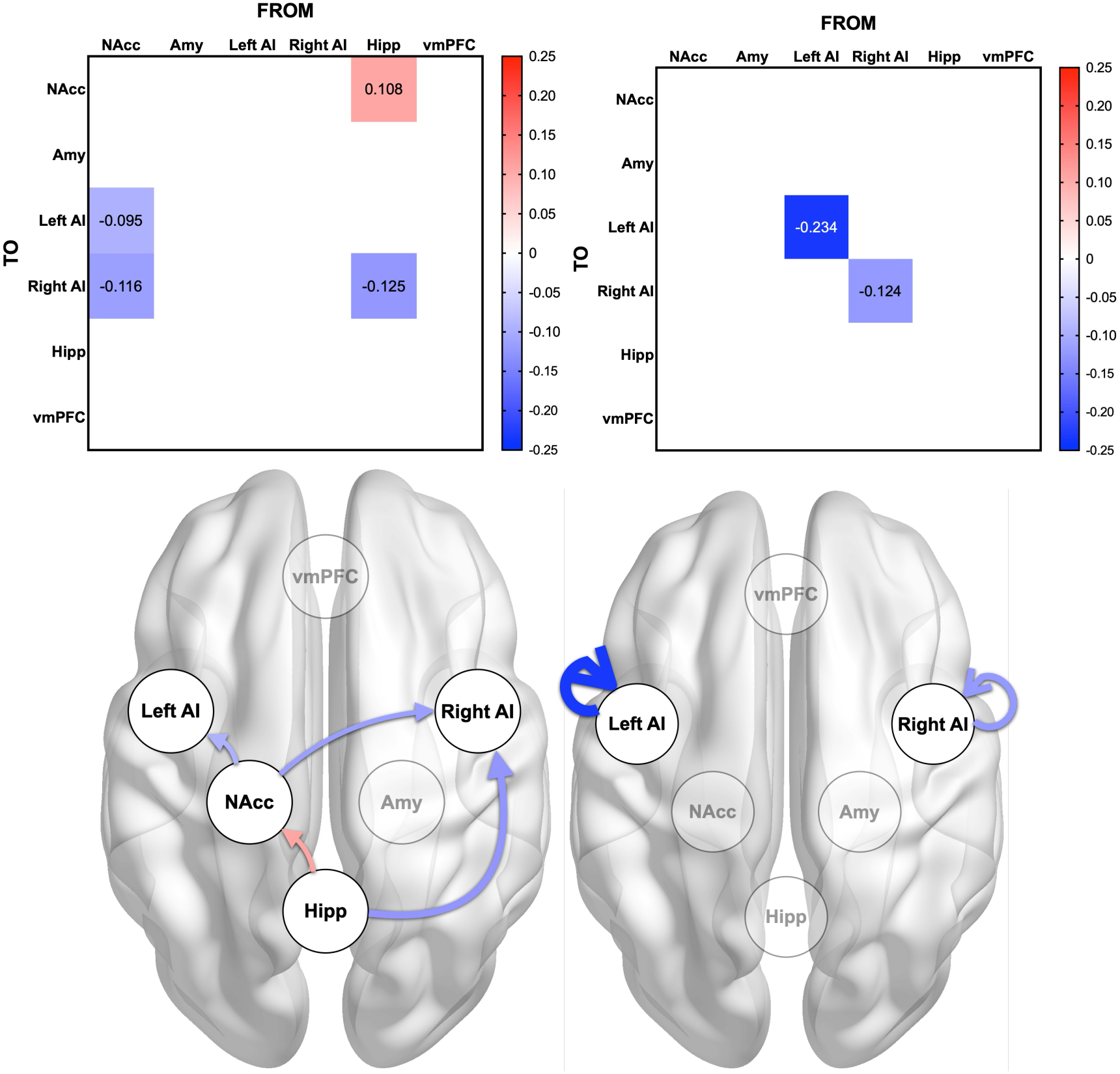
In the longer term, ibogaine is associated with decreases in the local excitability and the afferent connectivity of anticipation circuitry. EC were derived from the same single-level PEB analysis of spectral DCM parameters as Figure 2. *N* = 14 and *N* = 11 participants with AUD had resting-state fMRI scans at BL and 1M, respectively. This time, connections reaching posterior probability Pp > 0.95 are shown for the 1M timepoint, rather than IP. In the heatmaps (top row), cell color encodes the posterior expected value (Ep) of each EC parameter. Between-region (off-diagonal) Ep and self-connection (diagonal) Ep are shown in two separate columns because they are on different scales. Off-diagonal Ep values are in Hz; that is, for every 0.1 increase in Ep, the rate at which the source region drives the target region increases by 0.1 Hz. On the other hand, diagonal Ep values are log-scaled multipliers of each region’s default self-inhibition rate. The sign of the self-connection parameters was flipped so that their interpretation would be the same as that of the between-region parameters. Positive values (red) indicate increased excitatory drive (off-diagonal) or reduced self-inhibition (diagonal); negative values (blue) indicate the opposite. The bottom row displays the EC parameters projected onto the surface of the brain, with thickness and color of connections corresponding to the magnitude and sign of Ep values. At the 1M timepoint, ibogaine was associated with significant decreases in the EC from the NAcc to the left AI, from the NAcc to the right AI, and from the hippocampus to the right AI. The left AI and right AI became more self-inhibited. However, EC increased from the hippocampus to the NAcc.

**Table 3.** ECchanges from BL to 1M in participants with AUD. Significant connections (Pp > 0.95) identified by single-level PEB analysis of spectral DCM parameters. *N* = 14 and *N* = 11 participants with AUD had resting-state fMRI scans at both BL and 1M, respectively. Connections are classified as “Persisted” if also significant in the BL→IP comparison (Table 2) with the same direction of effect, or “Emerged” if significant only at the 1M timepoint.

| **From** | **To** | **Ep** | **95% CI** | **Pp** | **Direction** | **Classification** |
|---|---|---|---|---|---|---|
| NAcc | Left AI | −0.0954 | [−0.1798, −0.0111] | >0.999 | DECREASE | Persisted |
| NAcc | Right AI | −0.1155 | [−0.2132, −0.0179] | >0.999 | DECREASE | Emerged |
| Left AI | Left AI | −0.2341 | [−0.3418, −0.1264] | >0.999 | MORE self-inh (self-inh ×1.26) | Emerged |
| Right AI | Right AI | −0.1235 | [−0.2219, −0.0251] | >0.999 | MORE self-inh (self-inh ×1.13) | Emerged |
| Hippocampus | NAcc | 0.1075 | [0.0245, 0.1906] | >0.999 | INCREASE | Emerged |
| Hippocampus | Right AI | −0.1250 | [−0.2062, −0.0437] | >0.999 | DECREASE | Emerged |

Exploratory analyses were also performed on the changes in EC from IP to 1M, only in participants with AUD (**Supplementary Figure 5**; statistics reported in **Supplementary Table 8**). Several of these effects were consistent with the changes from BL to 1M in the same participants: the decrease in EC from the NAcc to right AI, the increase in EC from the hippocampus to the NAcc, the reduction in EC from the hippocampus to right AI, and the reductions in the local excitability of the left and right AI. On the other hand, some patterns reversed between IP and 1M, in comparison to the changes between BL and IP: EC increased from the NAcc to the amygdala, while the vmPFC and NAcc became less locally excitable, and the EC from the vmPFC to the right AI decreased.

Model fit was assessed for every session. The proportion of variance in the observed cross-spectra explained by the model was 67.3% ± 9.4% at baseline, 69.3% ± 9.7% at IP, and 70.9% ± 6.3% at 1M.

### SECTION 3.3. Reduction in drinking days is associated with multiple changes in the effective connectivity of the extended mesocorticolimbic reward and salience circuit

In a separate analysis, we tested the interaction effect between reduction in drinking days and time on EC, in participants with AUD (**Figure 4**; statistics reported in **Table 4**). Greater reductions in drinking days were associated with increases in EC from the NAcc to the amygdala, from the vmPFC to the NAcc, and from the right to the left AI. Decreases in the local excitability of the left AI, vmPFC, amygdala, and hippocampus were also related to larger reductions in drinking days. Only two of these edges also exhibited significant changes in EC between BL and 1M: decreases in the local excitability of the left AI and increases in EC from the vmPFC to the NAcc.

**Figure 4.**
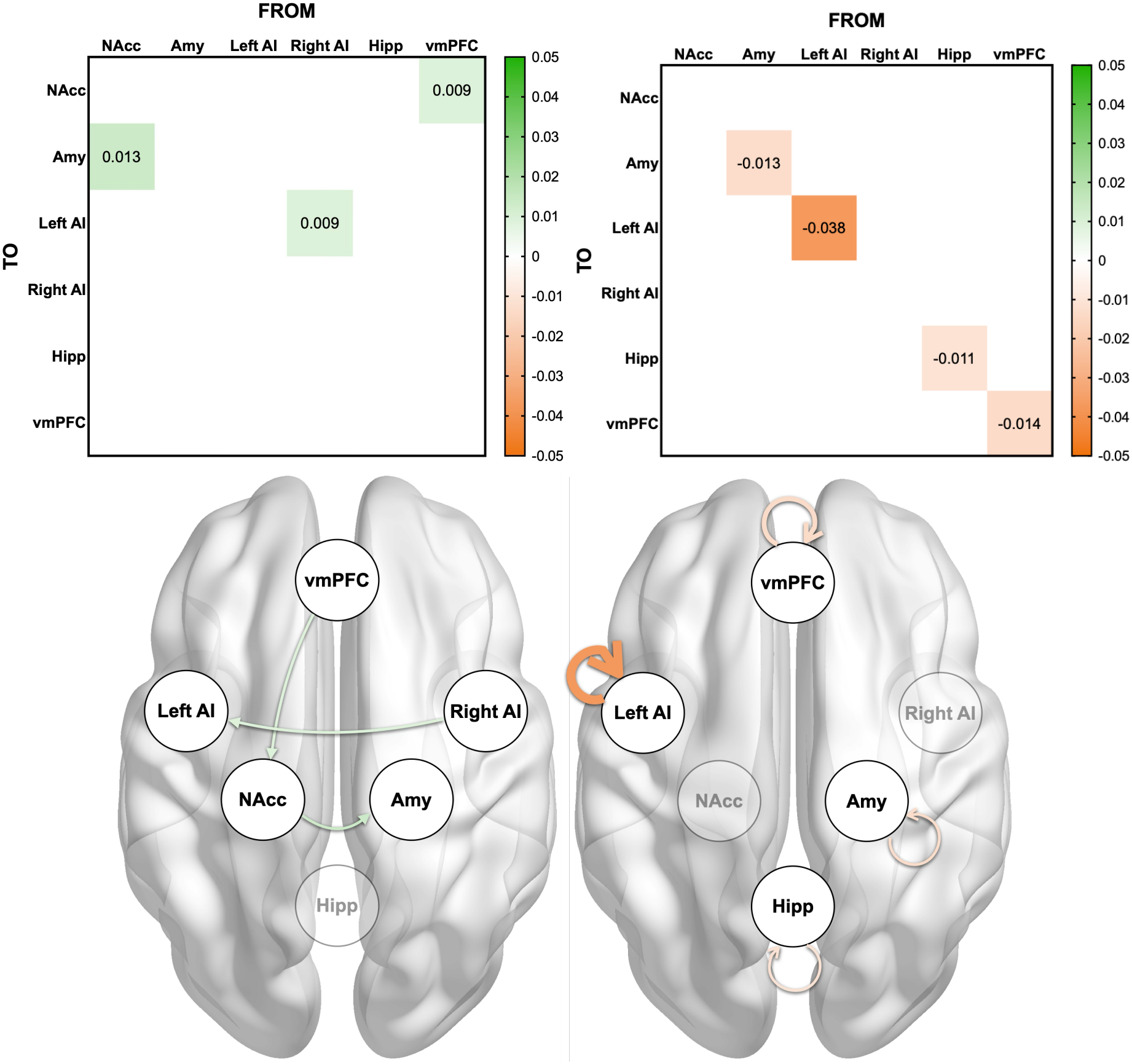
Greater reduction in drinking days at one month is associated with strengthened between-region coupling and decreased local excitability in negative emotion and anticipation circuitry. The Drinking Reduction × Time interaction was tested in a single-level PEB analysis of spectral DCM parameters, with mean-centered drinking reduction (BL − 1M) entered as a between-subject covariate. *N* = 11 participants with AUD (22 sessions) had fMRI and drinking days data at both BL and 1M. Only connections reaching posterior probability Pp > 0.95 are shown. Cell color of the heatmaps (top row) encodes the posterior expected value (Ep) of the interaction term, which represents the slope of connectivity change per day of drinking reduction. Between-region (off-diagonal) Ep and self-connection (diagonal) Ep are shown in two separate columns because they are on different scales. Off-diagonal Ep values are in Hz per day of drinking reduction; that is, an Ep of 0.01 means for each additional 1-day reduction in drinking days, the rate at which the source region drives the target region is 0.01 Hz higher. On the other hand, diagonal Ep values are log-scaled multipliers of each region’s default self-inhibition rate, per day of drinking reduction. The sign of the self-connection parameters was flipped so that their interpretation would be the same as that of the between-region parameters. Positive values (green) indicate greater reduction in drinking associated with higher EC (off-diagonal) or reduced self-inhibition (diagonal); negative values (orange) indicate greater reduction in drinking days associated with lower EC (off-diagonal) or increased self-inhibition (diagonal). The bottom row displays the EC parameters projected onto the surface of the brain, with thickness and color of connections corresponding to the magnitude and sign of Ep values. Increases in EC from the NAcc to the amygdala, from the right to left AI, and from vmPFC to NAcc were associated with fewer drinking days at 1M. Additionally, increased self-inhibition of the amygdala, left AI, hippocampus, and vmPFC were associated with fewer drinking days at 1M.

**Table 4.** ECchanges from BL to 1M and their relationship to reduction in alcohol drinking days in participants with AUD. Significant connections (Pp > 0.95) identified by a single-level PEB analysis of spectral DCM parameters, with mean-centered reduction in alcohol drinking days (BL − 1M) as a between-subject covariate, coded so that positive values indicate greater clinical improvement. *N* = 11 AUD subjects had fMRI and drinking days data at both BL and 1M. The Main Effect columns show the average BL→1M connectivity change across the subset cohort. The Drinking Reduction × Time Interaction columns show the slope of connectivity change per day of drinking reduction; positive Ep values indicate that subjects with greater drinking reductions show more positive connectivity change (or, on the diagonal, greater self-disinhibition). Blank cells indicate the effect did not reach Pp > 0.95 in that column. Bolded rows indicate connections that had significant main effects and significant drinking reduction × time interaction effects.

| **From** | **To** | **Main Effect (BL → 1M)** |  |  |  | **Drinking Reduction × Time Interaction** |  |  |  |
|  |  | **Ep** | **95% CI** | **Pp** | **Direction** | **Ep** | **95% CI** | **Pp** | **Direction** |
|---|---|---|---|---|---|---|---|---|---|
| NAcc | Left AI | −0.1233 | [−0.1944, −0.0521] | >0.999 | DECREASE | — | — | — | — |
| NAcc | Amygdala | — | — | — | — | 0.0134 | [0.0057, 0.0212] | >0.999 | improvement → INCREASE |
| Left AI | NAcc | 0.0785 | [0.0107, 0.1463] | >0.999 | INCREASE | — | — | — | — |
| **Left AI** | **Left AI** | **−0.1200** | **[−0.2226, −0.0174]** | **>0.999** | **MORE self-inhibition** | **−0.0376** | **[−0.0468, −0.0283]** | **>0.999** | **improvement → MORE self-inhibition** |
| Left AI | Amygdala | 0.1107 | [0.0221, 0.1992] | >0.999 | INCREASE | — | — | — | — |
| Right AI | Left AI | — | — | — | — | 0.0090 | [0.0022, 0.0158] | >0.999 | improvement → INCREASE |
| Right AI | Right AI | −0.1305 | [−0.2245, −0.0366] | >0.999 | MORE self-inhibition | — | — | — | — |
| Amygdala | Amygdala | — | — | — | — | −0.0132 | [−0.0215, −0.0048] | >0.999 | improvement → MORE self-inh (self-inh ×1.01 per day) |
| Hipp | Right AI | −0.1081 | [−0.1747, −0.0414] | >0.999 | DECREASE | — | — | — | — |
| Hipp | Hipp | — | — | — | — | −0.0110 | [−0.0201, −0.0020] | >0.999 | improvement → MORE self-inhibition |
| **vmPFC** | **NAcc** | **0.1266** | **[0.0510, 0.2021]** | **>0.999** | **INCREASE** | **0.0090** | **[0.0011, 0.0170]** | **>0.999** | **improvement → INCREASE** |
| vmPFC | vmPFC | — | — | — | — | −0.0140 | [−0.0228, −0.0052] | >0.999 | improvement → MORE self-inhibition |

Finally, we asked whether these interaction effects were large enough to predict alcohol outcomes in individual participants (**Supplementary Tables 9** and **10**). Across 11 leave-one-out folds, connectivity change in the withheld participant predicted their reduction in drinking days at *r* = 0.31 (one-tailed *p*= 0.18. This analysis predicted drinking days less accurately than the intercept-only baseline, which predicted each withheld participant’s drinking days based solely on the drinking days of the remaining 10 participants (mean absolute error between actual and predicted drinking days was 11.5 days for the leave-one-out analysis versus 9.1 days for the intercept-only analysis). The connections themselves were nonetheless stable across folds: re-estimating connections within each fold recovered the amygdala, left AI, and vmPFC self-connections in all 11 folds, NAcc→amygdala and right AI→left AI in 10 folds, the Hipp self-connection in 9, and vmPFC→NAcc in 7, whereas no connection outside this set was selected in more than 3 folds. The connections identified in the full sample were largely recovered when any single participant was withheld, indicating the group-level associations did not depend on one individual. However, these associations were too weak relative to between-participant variability to predict an individual’s reduction in drinking days.

### SECTION 3.4. Changes in theta and alpha power are correlated with reductions in drinking days

Finally, exploratory correlations were conducted between reductions in drinking days and changes in EEG measures of interest. Reductions in drinking days were significantly correlated with decreased theta power and increased alpha power at IP (**Supplementary Figure 6a**). Given these opposing correlations, we also explored the relationship between changes in the theta/alpha ratio and reductions in alcohol use. In participants with AUD, a greater reduction in drinking days was significantly correlated with a decrease in the theta/alpha ratio (**Supplementary Figure 6b**). Changes in beta power, gamma power, peak alpha frequency, and Lempel-Ziv complexity were not associated with changes in drinking days.

## SECTION 4. DISCUSSION

Our results showed that Ibogaine treatment was associated with a marked reduction in alcohol use in SOF veterans with TBI one month after treatment, and this change was sustained one year later. These clinical changes seen up to 1M were accompanied by a time-dependent reorganization of EC within an extended mesocorticolimbic reward and salience circuit. At IP, the most prominent changes involved the NAcc and ventromedial prefrontal cortex (vmPFC), including increased local excitability of both regions, reduced NAcc drive to the amygdala and left anterior insula AI, and increased vmPFC drive to the right AI. By 1M, this acute configuration had largely given way to a different pattern, centered on the AI: both anterior insulae became more self-inhibited, while input from the NAcc and hippocampus to the AI decreased. Greater increases in left AI self-inhibition were also associated with larger reductions in drinking. Clinical improvement was further associated with increased vmPFC-to-NAcc connectivity and increased self-inhibition within the amygdala, hippocampus, and vmPFC. Together, these findings may suggest that the neural effects associated with ibogaine evolve over time, progressing from an acute alteration of reward and valuation systems toward a more persistent reorganization of salience, interoceptive, and regulatory circuitry.

Our findings provide mixed support for our original hypotheses. First, consistent with our clinical hypothesis, participants with AUD reported significantly fewer drinking days one month after ibogaine treatment, with reductions persisting in those assessed at later follow-up timepoints. Regarding our neural hypotheses, we predicted increased EC from the vmPFC to subcortical regions at both IP and 1M, reflecting enhanced top-down control. This hypothesis was partially supported: vmPFC-to-NAcc connectivity increased at 1M in the analysis of participants with complete drinking and imaging data, and this increase was associated with greater reductions in drinking, but no corresponding increase was detected at IP. In contrast, our hypotheses of decreased outgoing EC from the AI and amygdala were not supported. Rather than reducing the AI’s influence over other regions, ibogaine was associated with increased self-inhibition of the bilateral AI at 1M, alongside reduced inputs from the NAcc and hippocampus. Similarly, although we did not observe the predicted decreases in outgoing amygdala connectivity, greater amygdala self-inhibition was associated with larger reductions in drinking. Thus, while the findings were broadly consistent with our expectation that ibogaine would alter circuits involved in cognitive control, salience processing, and negative affect, the specific mechanisms differed from those initially hypothesized. In particular, the results suggest that changes in the intrinsic excitability of the AI and amygdala, rather than reductions in their outgoing influence, may contribute to clinical improvement.

The changes in the NAcc at IP are particularly notable given the key role that this region plays in the ‘binge/intoxication’ stage of drug addiction, according to the framework of Koob & Volkow (2016).^26^

The NAcc is a major component of the ventral striatum and a central node of the mesolimbic reward system, integrating dopaminergic input from the ventral tegmental area.^46–48^ All addictive drugs, including alcohol, increase dopamine signaling within the NAcc, which has been associated with subjective ratings of drug liking and feeling high in humans.^47,49^ Dopamine in the NAcc also contributes to the assignment of motivational value to cues and actions, such that repeated drug exposure can progressively strengthen the ability of alcohol-associated stimuli to attract attention and drive alcohol seeking.^48,50^

Thus, the acute increase in NAcc excitability after ibogaine should not necessarily be interpreted as an increase in reward sensitivity. It occurred alongside reductions in NAcc-to-amygdala and NAcc-to-left-AI connectivity. Here, NAcc became more locally excitable while exerting less influence over two regions involved in affective and salience processing. The effects of ibogaine may therefore depend not only on activity within individual reward regions, but also on how signals generated within reward circuitry propagate through the wider addiction network. Indeed, in other studies, AUD is associated with increased (undirected) functional connectivity between the NAcc and the insula, while other substance use disorders elevate (undirected) functional connectivity between the nucleus accumbens and the amygdala.^51–53^ By weakening these connections, ibogaine may reduce the extent to which reward-related signals recruit circuits that contribute to negative affect and anticipation stages of addiction.^26^

The concurrent increase in vmPFC excitability and vmPFC-to-right-AI connectivity further suggests that ibogaine acutely alters the balance between cortical valuation systems. Loss of prefrontal regulation is a major feature of the preoccupation/anticipation stage in the Koob–Volkow model and is thought to contribute to impaired control over drug seeking.^26^ Consistent with this model, individuals with AUD show blunted engagement of the vmPFC during stress and alcohol-cue exposure, which correlates with craving and relapse.^54,55^ EC studies also demonstrated reduced local excitability of the vmPFC in patients with AUD.^56^ Therefore, the increase in vmPFC excitability immediately after ibogaine may indicate enhanced recruitment of a top-down control circuit that is typically compromised in AUD, enabling the participants in this study to better regulate and evaluate their alcohol use.^56^ At 1M, ibogaine was also associated with elevated EC from the vmPFC to the NAcc. In the Koob–Volkow model, addiction involves weakened prefrontal regulation of subcortical reward systems, which is supported by studies demonstrating that AUD decreases EC and functional and structural connectivity from PFC to the NAcc.^26,57–59^ Ibogaine may improve the brain’s ability to curb the rewarding effects of alcohol by strengthening top-down prefrontal influence over the NAcc. The association between greater vmPFC-to-NAcc connectivity and larger reductions in drinking further suggests that restoration of this pathway may contribute to improved control over alcohol use.

Importantly, the neural changes observed at the immediate post-treatment assessment may partly reflect ongoing pharmacological effects of noribogaine, the primary active metabolite of ibogaine. Noribogaine is centrally active and has a substantially longer elimination half-life than ibogaine (approximately 28–49 hours), suggesting that it may remain present in the brain several days after administration.^60^ Thus, changes observed at this time point cannot be definitively distinguished from direct pharmacological effects, whereas changes persisting at 1M are less likely to reflect residual drug activity.

The strongest effects of ibogaine at 1M were centered on the anterior insula. Both the left and right AI showed greater self-inhibition, while NAcc-to-AI connectivity decreased bilaterally and hippocampus-to-right-AI connectivity decreased. Reduced NAcc-to-left-AI connectivity was already present immediately after ibogaine and persisted at one month, providing a potential bridge between the acute and later circuit configurations. The AI plays a key role in integrating interoceptive information with motivational and emotional states, and Koob & Volkow place the insula within the circuits underlying preoccupation with and anticipation of drug seeking.^26,34^ In particular, insular activity enables conditioned drug cues to evoke neural representations of the interoceptive effects of drug use, which leads to craving.^61–63^ Hence, AUD has been associated with heightened insular responses to aversive cues, in particular stimuli that induce social anxiety.^64,65^ Ibogaine may dampen the hyperreactivity of the AI and thereby prevent stressful cues from triggering the urge to drink. Given that ibogaine also reduces EC from the NAcc and hippocampus to the AI at 1M, reward-related information and memories about past alcohol use may exert less influence on alcohol cravings, further attenuating alcohol use.

Furthermore, greater inhibition of the AI at 1M was directly associated with reductions in drinking days. This result is consistent with prior research on AUD linking changes in insular connectivity to treatment response. Greater treatment-associated insula deactivation has been associated with longer time to alcohol relapse, whereas greater alcohol cue–induced insula activation predicts greater subsequent alcohol use.^66,67^ Additionally, psilocybin treatment of AUD is associated with decreased insula activation in response to alcohol-related cues, suggesting that reduced insular reactivity may be a common mechanism shared by multiple psychedelics.^68^ However, reduced NAcc-to-right-AI connectivity and greater left AI self-inhibition were also observed in participants without AUD, so the effects of ibogaine on the AI are not specific to AUD.

Notably, a prior SPECT case report found increased right-insular perfusion several days after sequential administration of ibogaine and 5-MeO-DMT in a patient with AUD.^28^ Although this finding differs from the increased AI self-inhibition observed here at 1M, the studies are not directly comparable: the prior report involved a single participant who received both ibogaine and 5-MeO-DMT, measured regional perfusion rather than EC, and assessed an earlier post-treatment timepoint. The apparent difference may therefore reflect the time-dependent evolution of ibogaine-associated neural effects, consistent with our finding that reduced AI excitability emerged at 1M rather than immediately after treatment.

One of the most striking features of these findings is that the pattern of ECchanged substantially between the IP and 1M timepoints. The decrease in NAcc-to-left-AI connectivity was the only effect that was maintained across timepoints. Thus, the longer-term state of the extended reward circuit was not simply an extension or amplification of the immediate post-acute response. Instead, ibogaine treatment was associated with a staged reconfiguration of the circuit; an early perturbation of reward and prefrontal circuitry was followed by a different, more distributed pattern involving reduced excitability and recruitment of the insula. Ibogaine may initially disrupt the coupling of reward circuitry with downstream addiction-related systems and subsequently establish a more stable state in which reward- and memory-related signals are less able to recruit the insular processes that promote craving and relapse. This evolution may explain how ibogaine treatment might yield clinical improvements that persist months after its acute psychoactive effects have resolved.^69^

The distinct EC changes observed in participants with and without AUD suggest that ibogaine does not result in a uniform pattern of connectivity across individuals. Instead, its effects may depend on the clinical condition of the individual. This was apparent both immediately after treatment and at 1M, when several connections changed in different directions across the AUD and non-AUD groups. For example, at IP, changes in reward and prefrontal circuitry were significantly greater in participants with AUD than participants without AUD. These divergent responses argue against a single, nonspecific effect of ibogaine on the mesocorticolimbic system. Instead, these findings suggest that the effects of ibogaine on mesocorticolimbic connectivity may depend on the underlying clinical and neurobiological characteristics of the individual. In participants with AUD, this could mean strengthening prefrontal influence over reward circuitry while dampening the recruitment of insular systems by reward- and memory-related signals, changes that are particularly relevant to compulsive alcohol use.

Exploratory EEG analyses also identified associations between acute changes in theta and alpha power and subsequent reductions in drinking. These preliminary findings provide complementary evidence that early electrophysiological changes may be associated with clinical outcomes in AUD, alongside the circuit-level effects identified with fMRI. These associations suggest that ibogaine may normalize aberrant AUD-related neurophysiology, as high theta power and low alpha power have previously been implicated in AUD.^70–72^ However, decreases in theta and increases in alpha after ibogaine treatment may also reflect changes in cortical vigilance. According to the EEG vigilance framework developed by Hegerl and colleagues, theta-dominant activity is associated with drowsiness, whereas alpha-dominant activity characterizes relaxed wakefulness.^73^ Given the well-established adverse effects of alcohol consumption on sleep, the observed changes could therefore indicate improved vigilance associated with reduced drinking and potentially improved sleep, rather than a direct effect of ibogaine on AUD-related neurophysiology.

Several limitations constrain interpretation of these findings. Most importantly, this study was open-label and observational, without a placebo or other control condition. The study was not specifically designed to assess substance use change as a primary outcome measure.^24^ Alcohol use was measured retrospectively through reported drinking days rather than through objective biomarkers or more detailed measures such as number of drinks per drinking day, and heavy drinking was assessed only as days drinking to intoxication. The AUD subgroup was small, and the analysis relating EC to drinking reduction included only 11 participants. Consistent with this, leave-one-out cross-validation indicated that although the interaction effects were recovered whenever any single participant was withheld, they were not large enough to predict an individual participant’s reduction in drinking days out of sample. These associations should therefore be interpreted as group-level relationships rather than as candidate individual-level biomarkers. Participants were exclusively male SOF veterans with extensive histories of TBI and high psychiatric comorbidity, which limits generalizability to the broader population with AUD. In addition, the DCM was intentionally restricted to six regions motivated by the Koob–Volkow framework.^26^ Other structures central to contemporary models of addiction, including dorsal striatal regions and extended-amygdala structures such as the bed nucleus of the stria terminalis, were not modeled.^74–76^ Likewise, except for the anterior insula, ROIs were specified as single bilateral nodes pooled across hemispheres, consistent with broad bilateral dysregulation documented across these regions in AUD^77,78^ and constrained by the need to limit model complexity given our sample size. Therefore, potential hemispheric lateralization within the NAcc, amygdala, hippocampus, and vmPFC could not be detected. The preprocessing pipeline also included global signal regression, which can have a minor effect on inter-regional coupling in DCM analysis.^79^ Exploratory EEG analyses did not correct for multiple comparisons. Finally, associations between connectivity change and drinking reduction cannot establish whether neural reorganization caused the decrease in alcohol consumption, resulted from reduced alcohol exposure, or reflected another process related to both. Indeed, Blaine et al. (2020) found that dysfunction in the vmPFC and ventral striatum was associated with fewer days of abstinence and predicted subsequent heavy drinking in patients with AUD.^80^ Thus, the association between increased vmPFC-to-NAcc EC and reduced drinking observed here may reflect neural adaptations to decreased alcohol consumption, rather than a direct effect of ibogaine.

## SECTION 5. CONCLUSION

This is the first study to identify neural correlates of changes in substance use after ibogaine treatment in multiple participants. Ongoing clinical trials are actively investigating the effect of ibogaine on neuronal dynamics in patients with other substance use disorders, such as opioid use disorder (Clinical Trial <u>NCT07226570</u>). We showed that a single ibogaine treatment is followed by durable reductions in alcohol use and by substantial reorganization of directional interactions among reward, salience, affective, memory, and prefrontal systems. Furthermore, these changes in neural circuitry evolved over time. Acute changes were concentrated in NAcc and vmPFC dynamics, whereas the one-month state was characterized by increased inhibition of the AI and reduced reward- and memory-related input into the AI. The association of drinking reduction with greater left AI self-inhibition, stronger vmPFC-to-NAcc connectivity, and greater amygdala self-inhibition further suggests that clinical improvement may involve coordinated changes spanning the binge/intoxication, withdrawal/negative-affect, and preoccupation/anticipation systems described by Koob and Volkow.^26^ These findings provide a circuit-level framework for future controlled studies of ibogaine for treating AUD.

## Data Availability

The deidentified human participant data reported in this study cannot be deposited in a public repository because they contain sensitive clinical and neuroimaging data from a vulnerable veteran population and are subject to Institutional Review Board-mandated controlled access. To request access, please contact the Stanford University Institutional Review Board and the corresponding author (Jason Tucciarone) with a research proposal and data security plan consistent with Stanford data-sharing requirements.

## ACKNOWLEDGMENTS

This work was made possible by the generous donations of Steve and Genevieve Jurvetson, the Effie and Wofford Cain Foundation, Eugene Jhong, the Saisei Foundation, Laura Keller, and by support from and collaboration with Veterans Exploring Treatment Solutions (VETS), Inc., a non-profit organization committed to advancing healthcare options for veterans. The funders played no role in study design, execution, data analysis, or preparation of the manuscript.

Several authors of this manuscript are employed by and receive financial support from the WOMEN Center of Excellence and/or the War Related Illness and Injury Study Center at the Veterans Affairs Palo Alto Healthcare System. The contents do not represent the views of the U.S. Department of Veterans Affairs or the United States Government.

We gratefully acknowledge the late Dr. Nolan Williams, who conceived and designed the study from which these data derive. This manuscript presents a secondary analysis of that work; Dr. Williams passed away prior to its completion and is therefore not included as an author, but the study itself, and the data underlying this analysis, exist because of his scientific vision and leadership.

## DECLARATION OF INTERESTS

M.S, A.A, J.P.C., A.D.G., and I.H.K. are named inventors in intellectual property relating to magnesium-ibogaine. I.H.K. currently receives a salary from and has equity/stock options in Soneira.

M.M.A. has served as a brain injury advisor for Soneira. All other investigators declare no competing interests.

## AUTHOR CONTRIBUTIONS

R.C.J. conducted the DCM analysis and contributed to writing the manuscript. K.S. conceptualized the DCM analysis and wrote the manuscript. J.A.G.S. and I.D.B. contributed to the drinking days analysis. J.I.L. conducted the EEG analysis. A.A., M.S., A.D.G., and S.H. acquired the fMRI data.

A.A. and M.S. preprocessed the fMRI data. J.P.C. assisted with study design and supported MISTIC study execution at Stanford. K.N.C. performed screening, psychological and cognitive assessments, supervised related scoring and data entry for MISTIC, and led MISTIC study execution at Stanford for all participants. J.N.K. designed, performed and interpreted the statistical analyses of the initial clinical outcomes from MISTIC (e.g., improvements in depression after ibogaine). I.H.K. assisted with MISTIC study design, supported MISTIC study execution at Stanford, and was protocol director for MISTIC at one point in time. M.A. and M.M.A. edited the manuscript. C.R. and J.T. co-supervised the project. J.T. conceptualized and contributed to the drinking days analysis. All authors contributed to editing the manuscript.

## DATA AND CODE AVAILABILITY

• Data: The deidentified human participant data reported in this study cannot be deposited in a public repository because they contain sensitive clinical and neuroimaging data from a vulnerable veteran population and are subject to Institutional Review Board-mandated controlled access. To request access, please contact the Stanford University Institutional Review Board and the corresponding author (Jason Tucciarone) with a research proposal and data security plan consistent with Stanford data-sharing requirements.

• All code uses existing functions implemented in SPM 25 and SPSS, version 31. For access to code, please contact the corresponding author (Kenneth Shinozuka).

## USE OF ARTIFICIAL INTELLIGENCE

OpenAI ChatGPT Sol 6.1 and Anthropic Claude Opus 5.5 were used to assist with writing and debugging analysis code. All AI-assisted code was reviewed and tested by the authors, who take responsibility for the final code and analyses. Additionally, ChatGPT and Claude were used to review and edit the text of the manuscript.

## Supplementary Materials

### Supplementary Methods 1. Participants

All research procedures were approved by the Stanford University Institutional Review Board (IRB). A total of 34 individuals were screened for participation, all of whom independently pre-arranged for ibogaine treatment. Exclusion criteria included the presence of neurological disorders (other than TBI-related effects), a history of psychotic symptoms, suicide risk as determined by the investigator, notable abnormalities on physical examination or unstable medical conditions, current participation in another drug or device trial, pregnancy, or any other factors that could affect participant safety or study involvement. Thirty met eligibility criteria and completed both pre- and IP (3-4 days after ibogaine) treatment assessments. The mean age was 44.9 years (s.d. = 7.5), and all participants were male and identified as male. 26 out of 30 participants were White, which is a limitation of this study; findings may not generalize to non-White participants. Race, age, sex, and gender were self-reported during the clinical interview at baseline. All 30 participants had a history of TBI, according to the Ohio State University screening for TBI exposure (OSU-TBI) and the Department of Defense TBI classification.^81,82^ Participants reported an average of 38.6 (s.d. = 52.4, n=27) prior TBIs, ranging in severity from mild (n = 28) to moderate (n = 1) and moderately severe (n = 1), as assessed using the Ohio State University TBI Identification Method. Psychiatric diagnoses at study entry, determined via the Mini International Neuropsychiatric Interview (MINI), included PTSD (n = 23), major depressive disorder (n = 15), anxiety disorder (n = 14), and alcohol use disorder (n = 15). In line with treatment safety protocols, participants discontinued medications with potential for negative interactions with ibogaine, including diuretics, CYP2D6-inhibiting medications, serotonergic medications (that is, any that may increase risk of serotonin syndrome), calcium channel blockers, β-blockers, benzodiazepines, stimulants, corticosteroids and all psychiatric medications.

### Supplementary Methods 2. Treatment and Study Timeline

The ibogaine experience was conducted at Ambio Life Sciences, which is a treatment facility outside of Tijuana, Mexico, coordinated through a grant by the non-profit Veterans Exploring Treatment Solutions (VETS). The treatment protocol involved oral administration of ibogaine (mean total dose = 12.1 ± 1.2 mg/kg). One to two hours prior to and 12 hours after ibogaine dosing, participants were treated with intravenous magnesium sulfate (1 g) to mitigate cardiovascular risks, particularly Q-T interval prolongation. Prior to dosing, participants underwent medical evaluation and preparatory sessions with a licensed therapist regarding the ibogaine experience. These sessions included intention setting, tools for setting expectations and psychological preparation for the ibogaine experience, including anxiety management. Integration support was made available following treatment, in which therapists helped patients to process emotions and insights from the ibogaine experience. No psychotherapy was provided during the dosing session itself. Because the psychoactive effects of ibogaine can persist for 24-72 hours or longer, participants remained under continuous medical monitoring for 72 hours post-administration. 2-3 days before scheduled ibogaine treatment, small groups of SOFs traveled to Stanford University for baseline measures. Patients returned to Stanford 3-4 days (IP timepoint) and 1 month post-treatment, with additional virtual follow-ups at 3, 6, 9, and 12 month post-treatment, when questions about alcohol consumption were repeated.

### Supplementary Methods 3. MRI acquisition, preprocessing, and analysis

All participants were screened for MRI safety before scanning procedures. All scans were acquired using a 3T GE Discovery MR750 scanner with a 32-channel head-neck imaging coil at the Center for Cognitive and Neurobiological Imaging at Stanford University. Whole-brain structural images were collected using GE’s BRAVO sequence (3-dimensional, T1-weighted [T1w], FOV = 256 x 256 mm, matrix = 256 x 256 voxels, TR = 6.39 ms, TE = 2.62 ms, slice thickness = 0.9 mm, flip angle = 12°).

One whole-brain dual BOLD-ASL scan was also acquired, but is not analysed in this study. Two 8-minute whole-brain resting-state scans were acquired consecutively and concatenated (TR = 1300 ms, TE = 30 ms, flip angle = 60°, slice multiband acceleration factor = 6, FOV = 230 x 230 mm, matrix = 128 x 128 voxels). All participants were instructed to keep their heads still and eyes open during the scan. During the resting-state task, they were asked to let their minds wander freely and avoid repetitive thoughts while attending to a white fixation cross on a black screen. Memory foam and inflatable padding were used to restrict head motion. Additionally, participants’ alertness was monitored using in-scanner video cameras.

All fMRI blood-oxygenation-level-dependent (BOLD) data were preprocessed using fMRIPrep 20.2.6, based on Nipype 1.7.0.^83–85^ Anatomical T1w images were skull stripped and corrected for intensity nonuniformity. Brain tissue segmentation of cerebrospinal fluid (CSF), white matter (WM), and grey matter was then performed on the brain-extracted T1w images. Finally, nonlinear registration was used to perform volume-based spatial normalization to standard spaces (MNI152NLin2009cAsym). The preprocessing steps were performed on both BOLD resting-state runs for each participant. First, a reference volume and its skull-stripped version were generated using a custom methodology of fMRIPrep. This was followed by an in-house pipeline applied, where all data were temporally despiked and spatially smoothed (6-mm full width at half maximum Gaussian kernel); nuisance variables from non-brain tissue signals (CSF, WM), global signal, and 24 motion parameters were regressed from the data; and a temporal bandpass filter (0.01–0.1 Hz) was applied.

The two preprocessed runs from each session were then concatenated into a single time series for VOI extraction and DCM inversion. The first seven volumes of the second run were discarded, yielding 731 volumes per session. Because nuisance regression and temporal filtering were performed within each run prior to concatenation, no filter was applied across the run boundary and no signal was shared between the two runs.

Head motion was quantified using framewise displacement (FD), computed in fMRIPrep for each run^84^. No volumes were censored, as spDCM requires continuous time series. FD time series were concatenated in the same way as the BOLD data, and mean FD was calculated for each session. Each measure was modelled with a linear mixed-effects model with timepoint, group and their interaction as fixed effects and a random intercept for each participant. Mean FD did not differ across timepoints (*F*_2,49.4_ = 0.21, p = 0.81) or between groups (*F*_1,26.7_ = 1.88, p = 0.18), and the change across timepoints did not differ between groups (*F*_2,49.4_= 0.33, p = 0.72).

### Supplementary Methods 4. Specificity of drinking-related effective connectivity changes

Participants in this sample suffered from not only AUD but also depression, post-traumatic stress disorder (PTSD), anxiety, and TBI. To evaluate whether the observed associations between reductions in alcohol consumption and shifts in EC were driven by concurrent improvement of depression or PTSD symptomatology, the drinking-covariate PEB model was re-estimated including a second interaction term for time by symptom improvement.

Clinical symptom reductions were computed as baseline minus 1M total severity scores on the MADRS and CAPS-5, mean-centered in identical fashion to drinking reductions. Because MADRS and CAPS-5 score changes were highly correlated (*r* = 0.90), these measures were evaluated in separate models. All algorithmic procedures, including within-subject modeling, precision component specifications, and BMR/BMA implementations, remained consistent with the primary analytical framework. Furthermore, model evidence across single-covariate specifications (drinking, MADRS, or CAPS-5 attenuation) was compared directly using model free energy. Each of the 7 circuit edges linked to reduced drinking days in our primary analysis persisted with strong evidence (Pp > 0.95) following statistical control for either depression or post-traumatic stress symptom changes, maintaining consistent directionality and effect estimates. One additional association, hippocampus to right AI, reached significance upon covarying for either outcome measure. Model evidence comparisons revealed that the drinking-covariate specification explained parameter variance superiorly relative to models containing MADRS (log Bayes factor = 8.5) or CAPS-5 attenuation (log Bayes factor = 9.5).

### Supplementary Methods 5. EEG acquisition, preprocessing, and analysis

Six minutes of EEG data were recorded per session as two 3-minute recordings while participants focused their gaze on a crosshair and let their minds wander naturally. The channels were positioned following the 10-10 system. The impedance of each channel was recorded for each EEG session; impedance was maintained below 10kΩ in over 80% of channels, and below 25kΩ in over 99% of channels.

EEG data were preprocessed offline in MATLAB using the EEGLAB toolbox and code from ARTIST, an automated EEG preprocessing tool.^85,86^ The experienced rater who performed all preprocessing steps was blind to each recording’s visit number and participant ID. EEG data were first downsampled to 1000 Hz, and notch (60Hz and harmonics), 1Hz high-pass and 50Hz low-pass filters were applied. Due to minor edge effects, the first and last second of each recording were trimmed. Noisy channels were then rejected in a semi-automated manner, and rejected channels were spherically interpolated (< 15% of channels). Data were then segmented into 2-second epochs, and noisy epochs were rejected (1.7-13.9% of epochs). Data were re-referenced to the average, and independent component analysis was performed, such that remaining ocular or muscle artifacts were removed. Data were then re-referenced to the average.

Welch’s method was used to compute 1-50Hz power spectral density (2s Hamming windows, 50% overlap). Outlier epochs were removed (broadband power *z*-score > 1.96; <7% of epochs). Power was then computed in theta (4-8Hz), alpha (8-13Hz), beta (13-30Hz), and gamma (30-50Hz) frequency bands, and normalized to broadband power. Peak alpha frequency was also calculated as the frequency (Hz) at which maximum power was detected within 7-14Hz. Given that we previously found the most prominent changes in EEG measures immediately post-treatment, analyses were focused on changes in EEG measures from baseline to the immediate-post time point.^43^

Lempel-Ziv complexity was calculated on 2s epochs with a 30Hz low-pass filter to mitigate potential muscle activity. A Hilbert Transform was used to calculate the average binarized envelope of the EEG signal, and the Lempel-Ziv Welch algorithm was applied to calculate LZc, which captures signal complexity within and across channels, and was previously found to be significantly reduced after ibogaine treatment.^43^ LZc was then normalized based on a binarized signal shuffled in time, and based on a phase-shuffled signal, as described previously.^43^

---

**Supplementary Figure 1.**
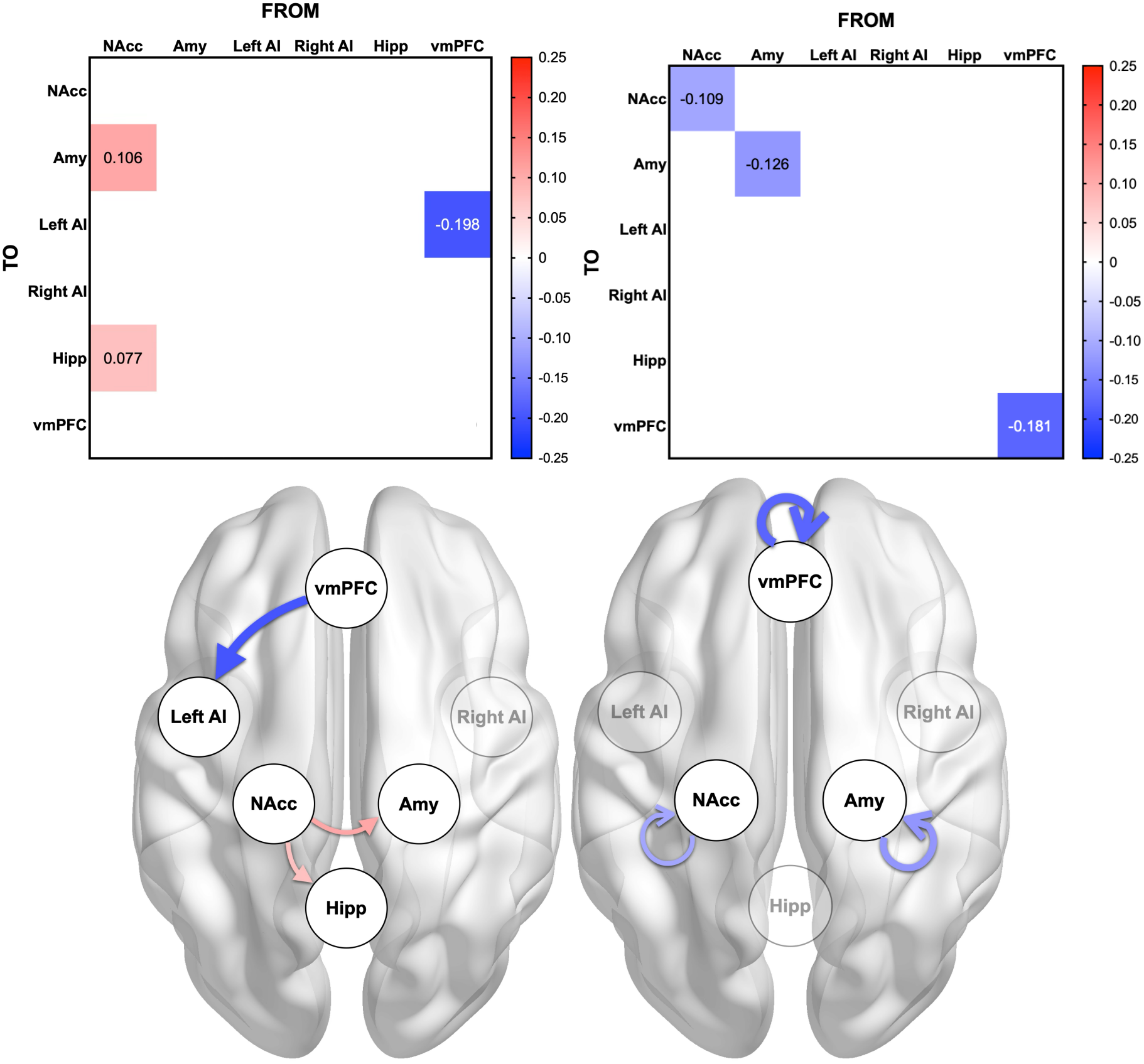
ECchanges from BL to IP in participants *without* AUD. EC changes were derived from a single-level PEB analysis of spectral DCM parameters in the non-AUD cohort. *N* = 14 participants without AUD had resting-state fMRI scans at both BL and IP. Only connections reaching posterior probability Pp > 0.95 at IP are shown. In the heatmaps (top row), cell color encodes the posterior expected value (Ep) of each EC parameter. Between-region (off-diagonal) Ep and self-connection (diagonal) Ep are shown in two separate columns because they are on different scales. Off-diagonal Ep values are in Hz; that is, for every 0.1 increase in Ep, the rate at which the source region drives the target region increases by 0.1 Hz. On the other hand, diagonal Ep values are log-scaled multipliers of each region’s default self-inhibition rate. The sign of the self-connection parameters was flipped so that their interpretation would be the same as that of the between-region parameters. Positive values (red) indicate increased excitatory drive (off-diagonal) or reduced self-inhibition (diagonal); negative values (blue) indicate the opposite. The bottom row displays the EC parameters projected onto the surface of the brain, with thickness and color of connections corresponding to the magnitude and sign of Ep values. In veterans without AUD, ibogaine was associated with significant decreases in EC from the vmPFC to the left AI, as well as increased self-inhibition of the vmPFC, NAcc, and amygdala, at the IP timepoint. EC increased from the NAcc to the amygdala and from the NAcc to hippocampus. None of these effects were present in the AUD cohort at the IP timepoint.

**Supplementary Figure 2.**
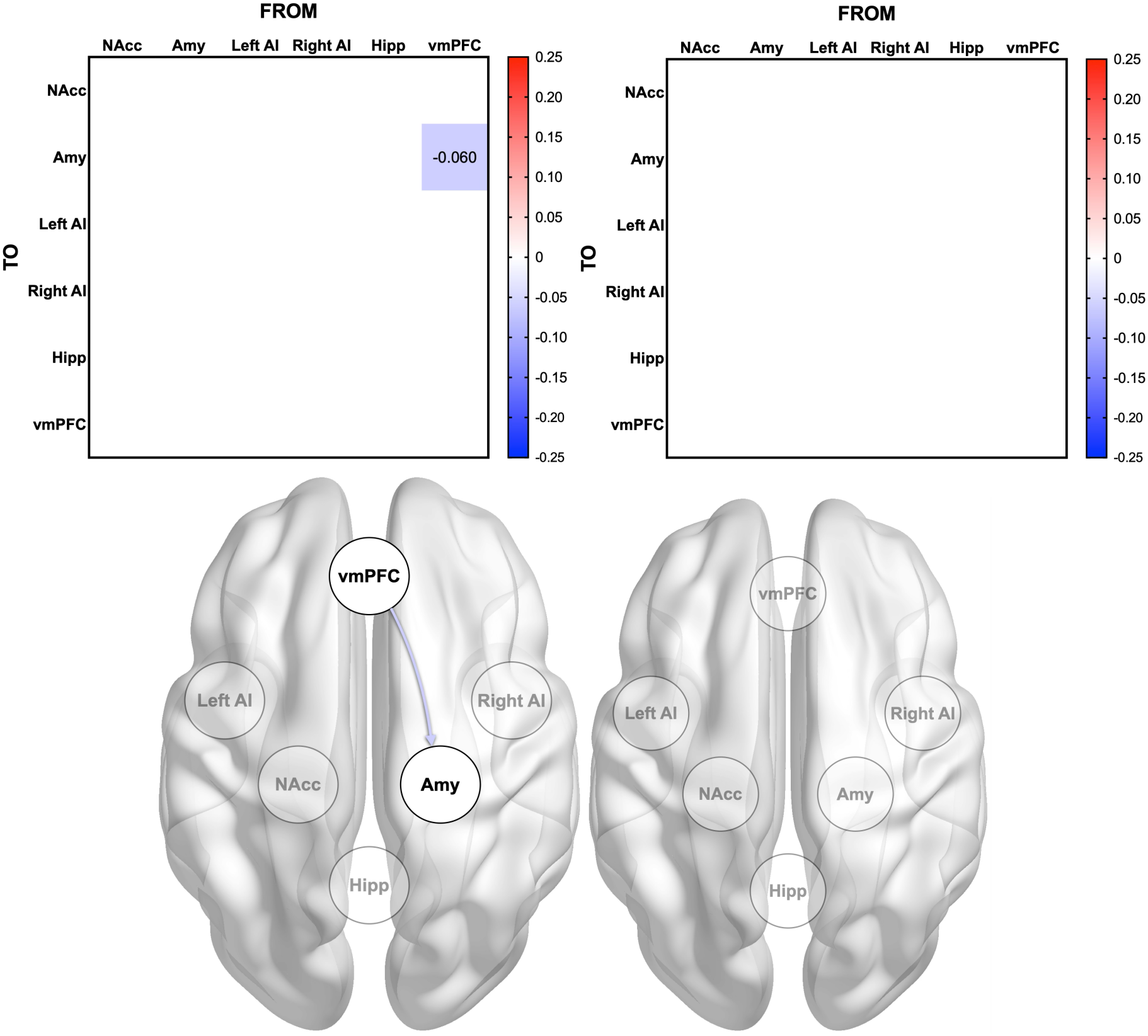
**ECchanges from BL to IP in all veterans, both with and without AUD**. EC changes were derived from a single-level PEB analysis of spectral DCM parameters in all participants. *N* = 28 and *N* = 27 participants had resting-state fMRI scans at both BL and IP, respectively. Only connections reaching posterior probability Pp > 0.95 at IP are shown. In the heatmaps (top row), cell color encodes the posterior expected value (Ep) of each EC parameter. Between-region (off-diagonal) Ep and self-connection (diagonal) Ep are shown in two separate columns because they are on different scales. Off-diagonal Ep values are in Hz; that is, for every 0.1 increase in Ep, the rate at which the source region drives the target region increases by 0.1 Hz. On the other hand, diagonal Ep values are log-scaled multipliers of each region’s default self-inhibition rate. The sign of the self-connection parameters was flipped so that their interpretation would be the same as that of the between-region parameters. Positive values (red) indicate increased excitatory drive (off-diagonal) or reduced self-inhibition (diagonal); negative values (blue) indicate the opposite. The bottom row displays the EC parameters projected onto the surface of the brain, with thickness and color of connections corresponding to the magnitude and sign of Ep values. Ibogaine was associated with significant decreases in EC from the vmPFC to the amygdala. No other changes were significant.

**Supplementary Figure 3.**
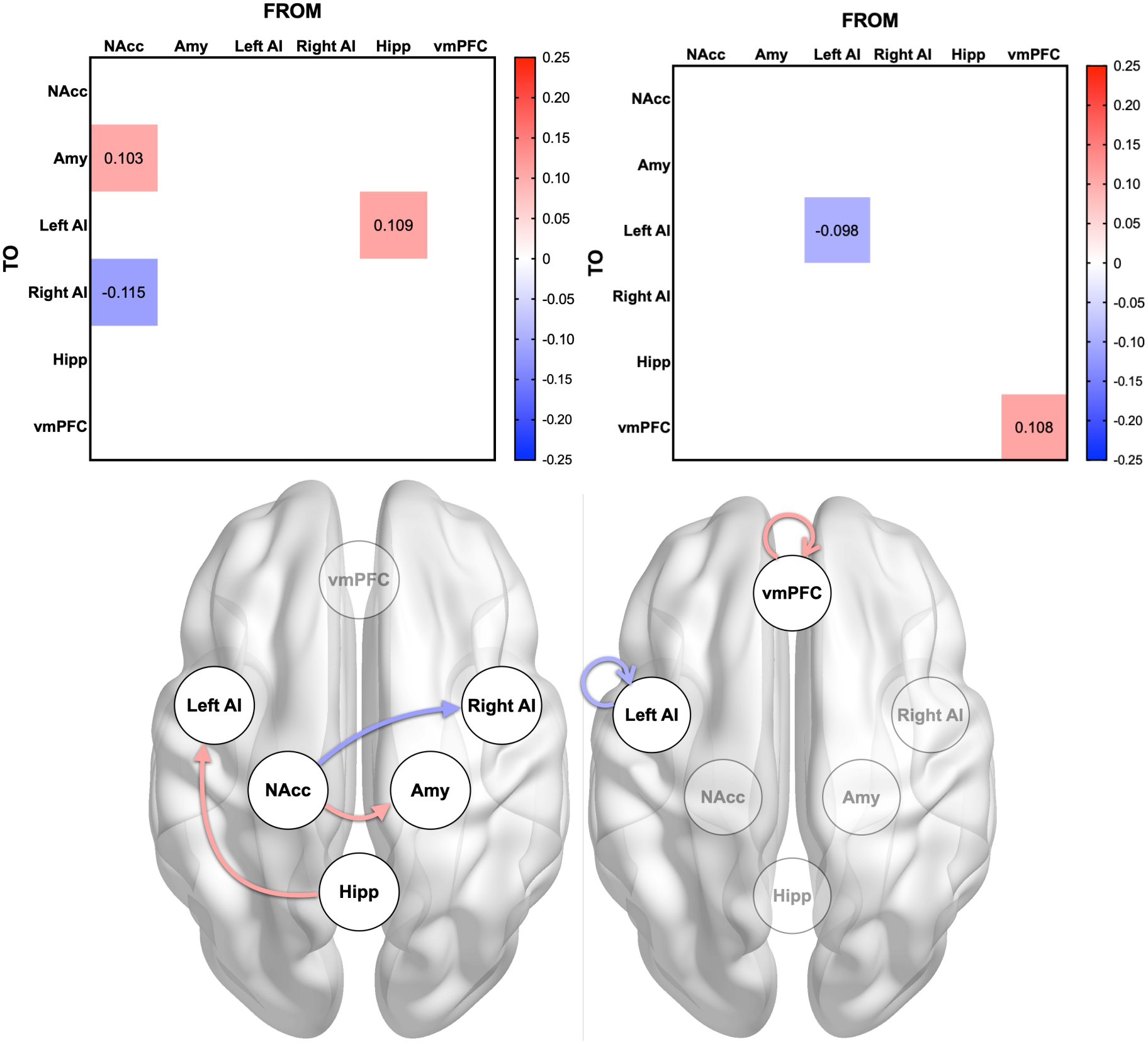
EC changes from BL to 1M in participants *without* AUD. EC changes were derived from a single-level PEB analysis of spectral DCM parameters in the non-AUD cohort. *N* = 14 participants without AUD had resting-state fMRI scans at both BL and 1M. Only connections reaching posterior probability Pp > 0.95 at 1M are shown. In the heatmaps (top row), cell color encodes the posterior expected value (Ep) of each EC parameter. Between-region (off-diagonal) Ep and self-connection (diagonal) Ep are shown in two separate columns because they are on different scales. Off-diagonal Ep values are in Hz; that is, for every 0.1 increase in Ep, the rate at which the source region drives the target region increases by 0.1 Hz. On the other hand, diagonal Ep values are log-scaled multipliers of each region’s default self-inhibition rate. The sign of the self-connection parameters was flipped so that their interpretation would be the same as that of the between-region parameters. Positive values (red) indicate increased excitatory drive (off-diagonal) or reduced self-inhibition (diagonal); negative values (blue) indicate the opposite. The bottom row displays the EC parameters projected onto the surface of the brain, with thickness and color of connections corresponding to the magnitude and sign of Ep values. In veterans without AUD, ibogaine was associated with significant increases in EC from the NAcc to the amygdala, from the hippocampus to the left AI, and from the vmPFC to itself. EC from the NAcc to the right AI and from the left AI to itself decreased. Reductions in EC from the NAcc to the right AI, and from the left AI to itself, are consistent with EC changes in the AUD cohort at 1M.

**Supplementary Figure 4.**
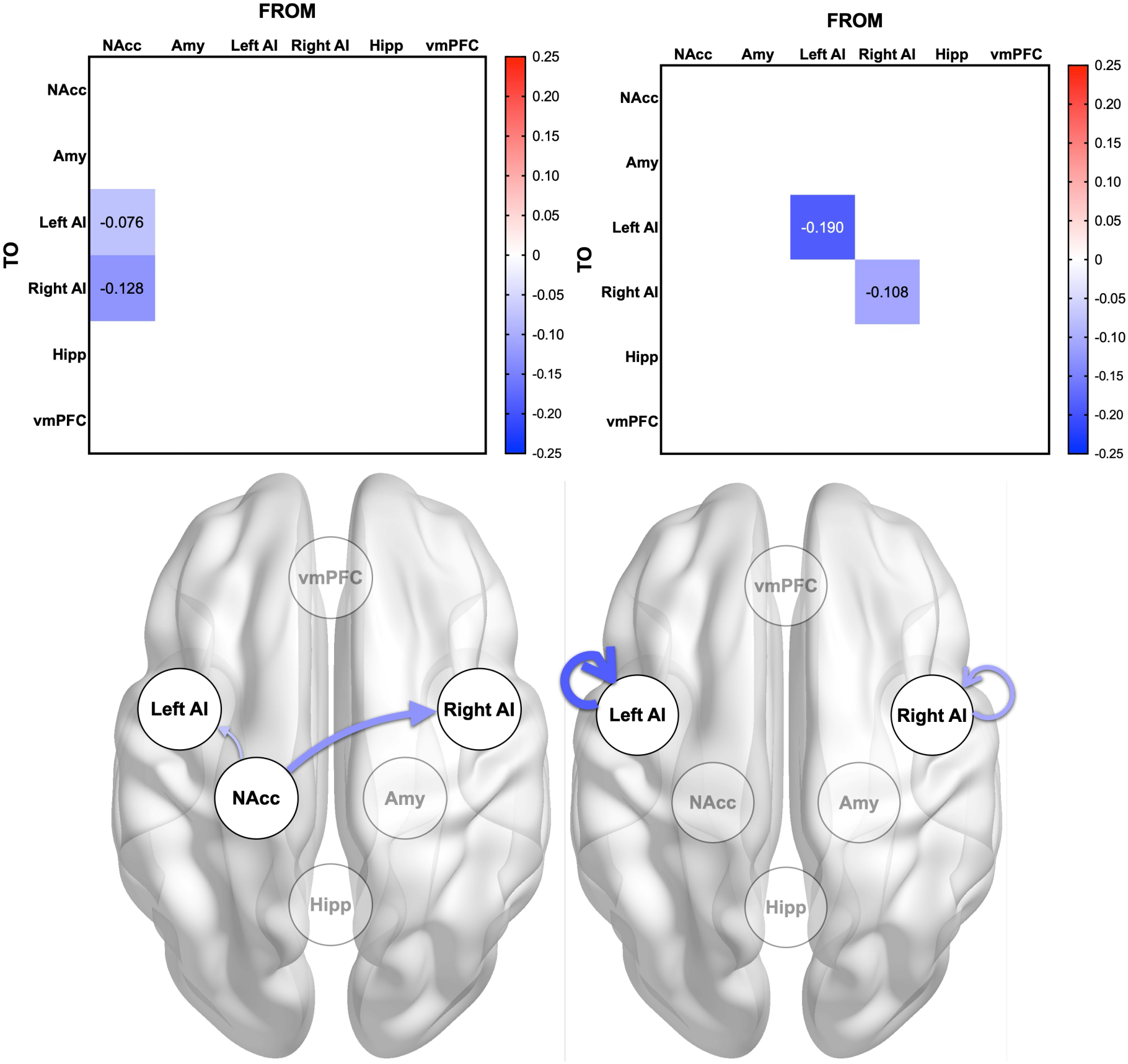
**EC changes from BL to 1M in all veterans, both with and without AUD**. EC changes were derived from a single-level PEB analysis of spectral DCM parameters in all participants. *N* = 28 and *N* = 25 participants had resting-state fMRI scans at both BL and 1M, respectively. Only connections reaching posterior probability Pp > 0.95 at 1M are shown. In the heatmaps (top row), cell color encodes the posterior expected value (Ep) of each EC parameter. Between-region (off-diagonal) Ep and self-connection (diagonal) Ep are shown in two separate columns because they are on different scales. Off-diagonal Ep values are in Hz; that is, for every 0.1 increase in Ep, the rate at which the source region drives the target region increases by 0.1 Hz. On the other hand, diagonal Ep values are log-scaled multipliers of each region’s default self-inhibition rate. The sign of the self-connection parameters was flipped so that their interpretation would be the same as that of the between-region parameters. Positive values (red) indicate increased excitatory drive (off-diagonal) or reduced self-inhibition (diagonal); negative values (blue) indicate the opposite. The bottom row displays the EC parameters projected onto the surface of the brain, with thickness and color of connections corresponding to the magnitude and sign of Ep values. Ibogaine was associated with significant decreases in EC from the NAcc to the right AI, and from the NAcc to the left AI, as well as increased self-inhibition of the left and right AI. All of these are consistent with changes in EC in the AUD cohort.

**Supplementary Figure 5.**
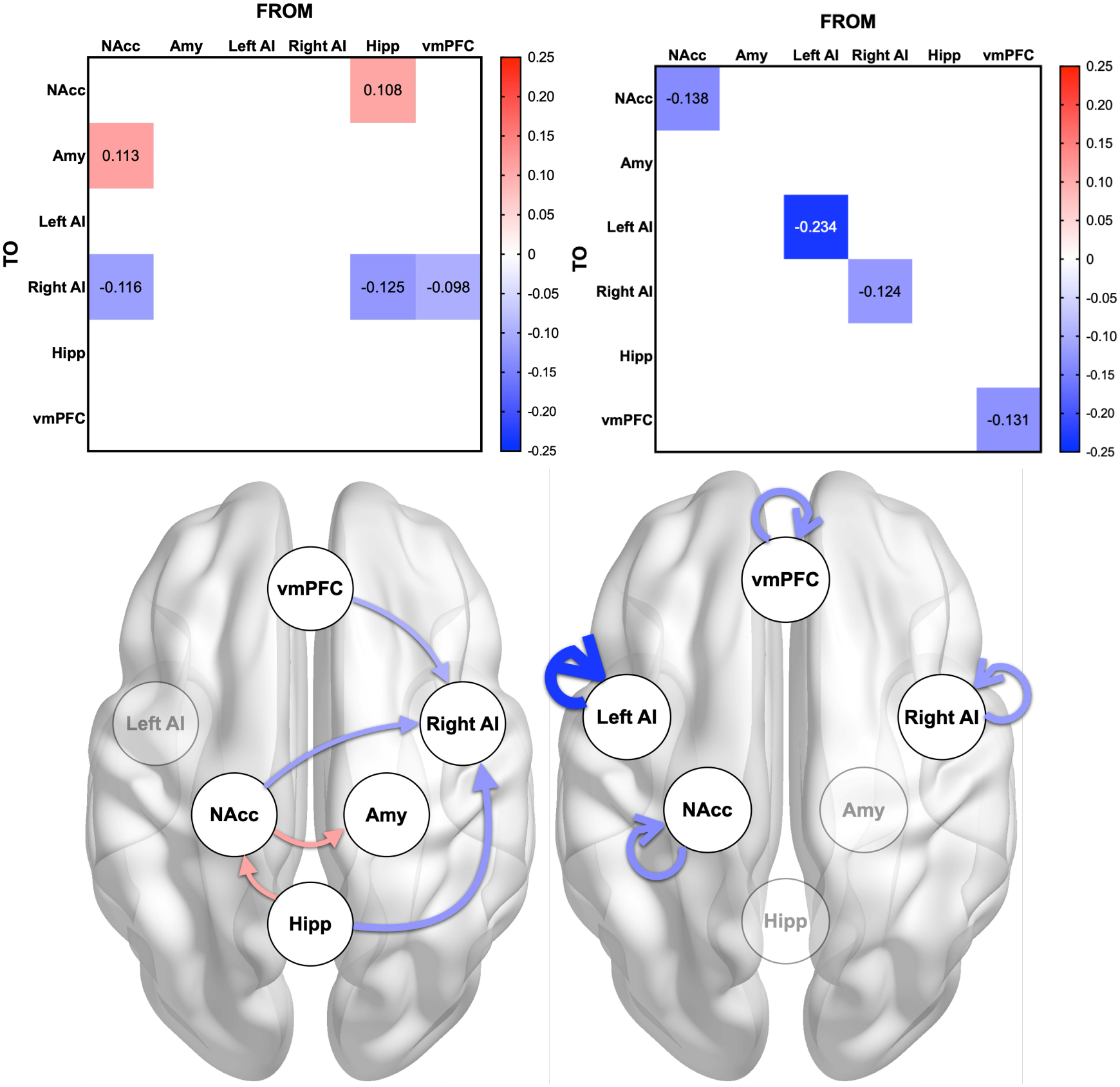
EC changes from IP to 1M in participants with AUD. EC changes were derived from a single-level PEB analysis of spectral DCM parameters. *N* = 13 and *N* = 11 participants with AUD had resting-state fMRI scans at IP and 1M, respectively. Rather than being a regressor in the PEB’s design, the IP → 1M effect is a post-hoc linear contrast (the Pre→1M effect minus the Pre→IP effect). Posterior probability (Pp) was computed analytically from the Bayesian model average posterior, combining the variance of both effects and their covariance, rather than from the Bayesian model reduction used for the Pre→IP and Pre→1M effects. Only connections reaching posterior probability Pp > 0.95 at IP are shown. In the heatmaps (top row), cell color encodes the posterior expected value (Ep) of each EC parameter. Between-region (off-diagonal) Ep and self-connection (diagonal) Ep are shown in two separate columns because they are on different scales. Off-diagonal Ep values are in Hz; that is, for every 0.1 increase in Ep, the rate at which the source region drives the target region increases by 0.1 Hz. On the other hand, diagonal Ep values are log-scaled multipliers of each region’s default self-inhibition rate. The sign of the self-connection parameters was flipped so that their interpretation would be the same as that of the between-region parameters. Positive values (red) indicate increased excitatory drive (off-diagonal) or reduced self-inhibition (diagonal); negative values (blue) indicate the opposite. The bottom row displays the EC parameters projected onto the surface of the brain, with thickness and color of connections corresponding to the magnitude and sign of Ep values. At the 1M timepoint relative to IP, ibogaine was associated with significant decreases in the EC from the NAcc to the right AI, from the vmPFC to the right AI, and from the hippocampus to the right AI, as well as increased self-inhibition of the NAcc, left and right AI, and vmPFC. Meanwhile, EC from the NAcc to the amygdala and from the hippocampus to the NAcc increased.

**Supplementary Figure 6.**
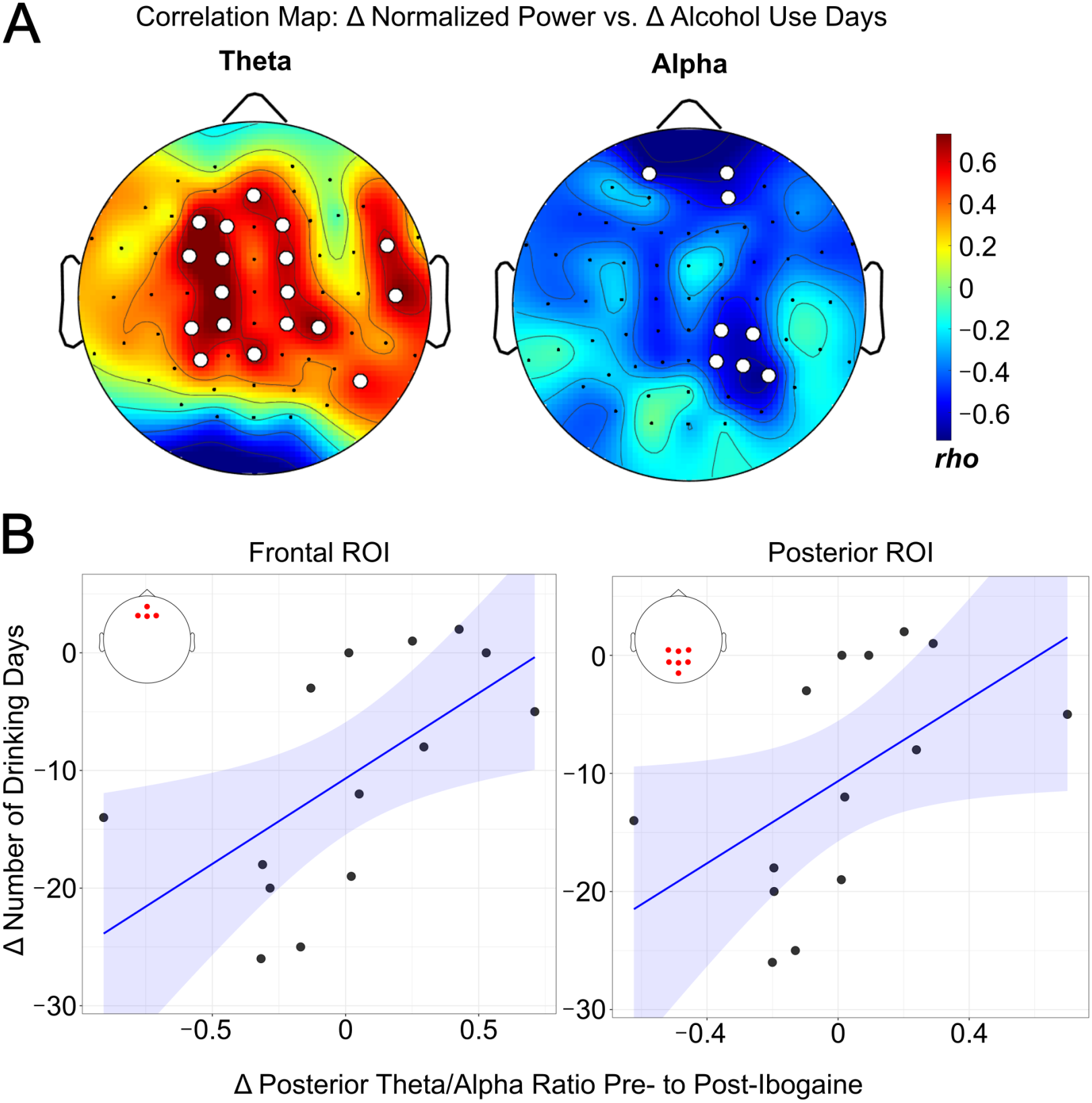
Correlation between EEG power and changes in drinking days. **A**. Topoplots of the channel-wide correlations between changes in theta and alpha power from baseline to post-ibogaine and the reduction in the number of drinking days at 1M. A greater reduction in drinking days was associated with a decrease in theta power and increase in alpha power at IP. White circles indicate Spearman’s correlation p < 0.05 (uncorrected). **B**. Scatterplots of changes in the theta/alpha ratio post-ibogaine in frontal and posterior regions of interest vs. reductions in the number of drinking days post-ibogaine.

**Supplementary Table 1.** List of regions measured in the DCM analysis. Name of the region, the label of the region in the Harvard-Oxford atlas, and the MNI coordinates of the center of the region are denoted. Note that two sets of MNI coordinates are provided, one for each hemisphere, for bilateral regions.

| **Node** | **Harvard-Oxford Mask Label** | **Sphere center(s) in MNI coordinates (x,y,z)** |
|---|---|---|
| NAcc (bilateral) | Accumbens | −10, 12, −7; 9, 13, −7 |
| Amygdala (bilateral) | Amygdala | −23, −5, −18; 23, −4, −18 |
| Left AI | Anterior insula, left | −33, 17, 4 |
| Right AI | Anterior insula, right | 34, 17, 4 |
| Hippocampus (bilateral) | Hippocampus | −24, −23, −14; 27, −21, −15 |
| vmPFC (bilateral) | Frontal medial + subcallosal | −5, 29, −8; 5, 30, −9 |

**Supplementary Table 2.** EC changes from BL to IP in participants without AUD. Significant connections (Pp > 0.95) identified by single-level PEB analysis of spectral DCM parameters in veterans without AUD. *N* = 14 participants without AUD had resting-state fMRI scans at both BL and IP. Ep values are in Hz for between-region connections and in log-scale Hz for self-connections , where positive Ep indicates reduced self-inhibition (greater excitability) and negative Ep indicates increased self-inhibition.

| **From** | **To** | **Ep** | **95% CI** | **Pp** | **Direction** |
|---|---|---|---|---|---|
| NAcc | NAcc | −0.1087 | [−0.1997, −0.0178] | >0.999 | MORE self-inhibition |
| NAcc | Amygdala | 0.1056 | [0.0285, 0.1826] | >0.999 | INCREASE |
| NAcc | Hippocampus | 0.0772 | [0.0045, 0.1499] | >0.999 | INCREASE |
| Amygdala | Amygdala | −0.1262 | [−0.2070, −0.0454] | >0.999 | MORE self-inhibition |
| vmPFC | Left AI | −0.1983 | [−0.2727, −0.1238] | >0.999 | DECREASE |
| vmPFC | vmPFC | −0.1805 | [−0.2840, −0.0771] | >0.999 | MORE self-inhibition |

**Supplementary Table 3.** Significant differences in EC changes from BL to IP between AUD and non-AUD participants. Significant connections (Pp > 0.95) identified by single-level PEB analysis of spectral DCM parameters, showing where change from BL to IP differed between participants with and without AUD. *n* = 14 AUD and *n* = 14 non-AUD had resting-state fMRI scans at BL; *n* = 13 AUD and *n* = 14 non-AUD at IP. Ep is the AUD-minus-non-AUD difference in within-subject change, in Hz for between-region connections and unitless (log-scaling) for self-connections, where positive Ep indicates reduced self-inhibition (greater excitability) and negative Ep indicates increased self-inhibition (lower excitability).

| **From** | **To** | **Ep** | **95% CI** | **Pp** | **Direction** |
|---|---|---|---|---|---|
| NAcc | NAcc | 0.2515 | [0.1275, 0.3754] | >0.999 | AUD > non-AUD |
| vmPFC | vmPFC | 0.3619 | [0.2356, 0.4881] | >0.999 | AUD > non-AUD |
| Left AI | Left AI | 0.1712 | [0.0352, 0.3072] | >0.999 | AUD > non-AUD |
| vmPFC | Left AI | 0.1996 | [0.0905, 0.3087] | >0.999 | AUD > non-AUD |
| vmPFC | Right AI | 0.1396 | [0.0313, 0.2479] | >0.999 | AUD > non-AUD |
| NAcc | Amygdala | −0.1628 | [−0.2748, −0.0509] | >0.999 | AUD < non-AUD |

**Supplementary Table 4.** EC changes from BL to IP in all participants, both with and without AUD. Significant connections (Pp > 0.95) identified by single-level PEB analysis of spectral DCM parameters in all veterans, both with and without AUD. *N* = 28 and *N* = 27 participants had resting-state fMRI scans at BL and IP, respectively. Ep values are in Hz for between-region connections and in log-scale Hz for self-connections , where positive Ep indicates reduced self-inhibition (greater excitability) and negative Ep indicates increased self-inhibition.

| **From** | **To** | **Ep** | **95% CI** | **Pp** | **Direction** |
|---|---|---|---|---|---|
| vmPFC | Amygdala | −0.0604 | [−0.1145, −0.0063] | >0.999 | DECREASE |

**Supplementary Table 5.**
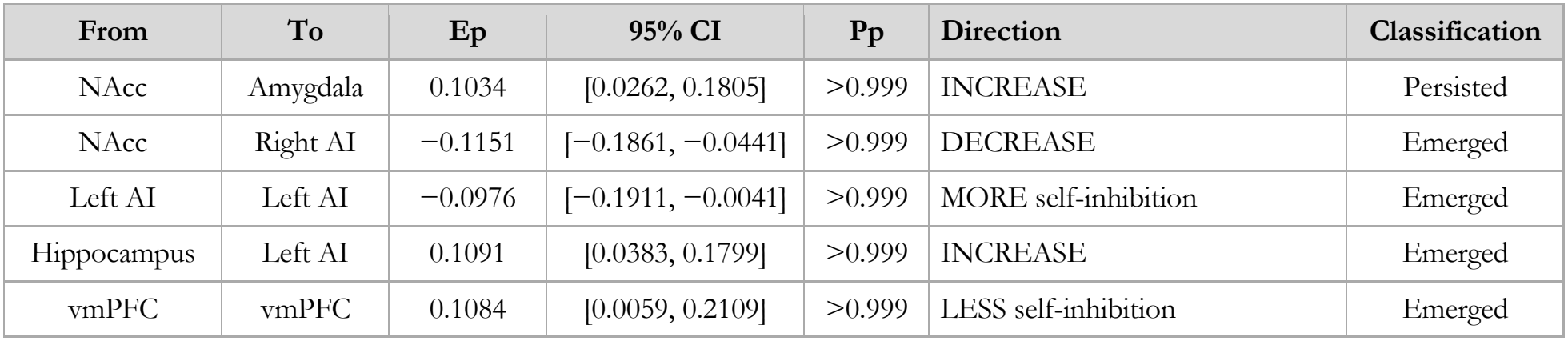
EC changes from BL to 1M in participants without AUD. Significant connections (Pp > 0.95) identified by single-level PEB analysis of spectral DCM parameters in veterans without AUD. *N* = 14 participants without AUD had resting-state fMRI scans at both BL and 1M. Ep values are in Hz for between-region connections and in log-scale Hz for self-connections , where positive Ep indicates reduced self-inhibition (greater excitability) and negative Ep indicates increased self-inhibition. Connections are classified as “Persisted” if also significant in the Pre→IP comparison (**Supplementary** Table 2) with the same direction of effect, or “Emerged” if significant only at the 1M timepoint.

| **From** | **To** | **Ep** | **95% CI** | **Pp** | **Direction** | **Classification** |
|---|---|---|---|---|---|---|
| NAcc | Amygdala | 0.1034 | [0.0262, 0.1805] | >0.999 | INCREASE | Persisted |
| NAcc | Right AI | −0.1151 | [−0.1861, −0.0441] | >0.999 | DECREASE | Emerged |
| Left AI | Left AI | −0.0976 | [−0.1911, −0.0041] | >0.999 | MORE self-inhibition | Emerged |
| Hippocampus | Left AI | 0.1091 | [0.0383, 0.1799] | >0.999 | INCREASE | Emerged |
| vmPFC | vmPFC | 0.1084 | [0.0059, 0.2109] | >0.999 | LESS self-inhibition | Emerged |

**Supplementary Table 6.** Significant differences in EC changes from BL to 1M between AUD and non-AUD participants. Significant connections (Pp > 0.95) identified by single-level PEB analysis of spectral DCM parameters, showing where change from BL to 1M differed between participants with and without AUD. *n* = 14 AUD and *n* = 14 non-AUD had resting-state fMRI scans at BL; *n* = 11 AUD and *n* = 14 non-AUD at 1M. Ep is the AUD-minus-non-AUD difference in within-subject change, in Hz for between-region connections and unitless (log-scaling) for self-connections, where positive Ep indicates reduced self-inhibition (greater excitability) and negative Ep indicates increased self-inhibition (lower excitability).

| **From** | **To** | **Ep** | **95% CI** | **Pp** | **Direction** |
|---|---|---|---|---|---|
| Hippocampus | Left AI | −0.1719 | [−0.2813, −0.0625] | >0.999 | AUD < non-AUD |
| Hippocampus | Right AI | −0.1295 | [−0.2427, −0.0164] | >0.999 | AUD < non-AUD |

**Supplementary Table 7.** EC changes from BL to 1M in all participants, both with and without AUD. Significant connections (Pp > 0.95) identified by single-level PEB analysis of spectral DCM parameters in all veterans, both with and without AUD. *N* = 28 and *N* = 25 participants had resting-state fMRI scans at BL and 1M, respectively. Ep values are in Hz for between-region connections and in log-scale Hz for self-connections , where positive Ep indicates reduced self-inhibition (greater excitability) and negative Ep indicates increased self-inhibition. Connections are classified as “Persisted” if also significant in the Pre→IP comparison (**Supplementary** Table 4) with the same direction of effect, or “Emerged” if significant only at the 1M timepoint.

| **From** | **To** | **Ep** | **95% CI** | **Pp** | **Direction** | **Classification** |
|---|---|---|---|---|---|---|
| NAcc | Left AI | −0.0755 | [−0.1325, −0.0184] | >0.999 | DECREASE | Emerged |
| NAcc | Right AI | −0.1280 | [−0.1845, −0.0715] | >0.999 | DECREASE | Emerged |
| Left AI | Left AI | −0.1899 | [−0.2634, −0.1165] | >0.999 | MORE self-inhibition | Emerged |
| Right AI | Right AI | −0.1081 | [−0.1775, −0.0387] | >0.999 | MORE self-inhibition | Emerged |

**Supplementary Table 8.** EC changes from immediate-post treatment (IP) to one-month post-treatment (1M) in participants with AUD. Significant connections (Pp > 0.95) identified by single-level PEB analysis of spectral DCM parameters. *N* = 13 and *N* = 11 participants with AUD had resting-state fMRI scans at IP and 1M, respectively. Connections are classified as “Persisted” if also significant in the Pre→IP comparison (Table 2) with the same direction of effect, “Emerged” if significant only at the 1M timepoint, and “Reversed” if significant in the Pre→IP comparison (Table 2) in the opposite direction of effect.

| **From** | **To** | **Ep** | **95% CI** | **Pp** | **Direction** | **Classification** |
|---|---|---|---|---|---|---|
| NAcc | NAcc | −0.1375 | [−0.2364, −0.0385] | 0.997 | MORE self-inhibition | Reversed |
| NAcc | Amygdala | 0.1132 | [0.0191, 0.2072] | 0.991 | INCREASE | Reversed |
| NAcc | Right AI | −0.1155 | [−0.2132, −0.0179] | 0.990 | DECREASE | Emerged |
| Left AI | Left AI | −0.2341 | [−0.3418, −0.1264] | >0.999 | MORE self-inhibition | Emerged |
| Right AI | Right AI | −0.1235 | [−0.2219, −0.0251] | 0.993 | MORE self-inhibition | Emerged |
| Hippocampus | NAcc | 0.1075 | [0.0245, 0.1906] | 0.994 | INCREASE | Emerged |
| Hippocampus | Right AI | −0.1250 | [−0.2062, −0.0437] | 0.999 | DECREASE | Emerged |
| vmPFC | Right AI | −0.0976 | [−0.1877, −0.0076] | 0.983 | DECREASE | Reversed |
| vmPFC | vmPFC | −0.1311 | [−0.2304, −0.0318] | 0.995 | MORE self-inhibition | Reversed |

**Supplementary Table 9.** Leave-one-out cross-validation of the drinking-covariate model: per-participant predictions. Each row reports one fold, in which that participant was withheld and the drinking-covariate PEB, Bayesian model reduction, and connection selection were re-estimated in the remaining ten participants. Positive values denote improvement (drinking days at BL minus 1M). “Connections selected” is the number of interaction parameters reaching Pp>0.95 in that fold and used as predictors; selection was identical for both analyses. Across folds, r = 0.31 (one-tailed p = 0.18, df = 9) for the PEB analysis, and r = 0.08 (p = 0.41) for the ordinary least-squares analysis; variance explained relative an intercept-only baseline predicting the training-fold mean of drinking days was negative in both cases (q^2^ = –0.71 and –0.30). Posterior variances returned by spm_dcm_ppd are not reported, as they were poorly calibrated in this sample, with 6 of 11 predictions falling more than two posterior standard deviations from the observed value.

| **Participant** | **Observed reduction (days)** | **Predicted, PEB (days)** | **Predicted, OLS (days)** | **Connections selected** |
|---|---|---|---|---|
| s004 | 12 | 6.0 | 11.6 | 7 |
| s010 | 19 | 9.1 | 2.2 | 10 |
| s012 | 19 | 40.0 | 29.4 | 7 |
| s015 | 0 | 3.1 | 10.2 | 9 |
| s016 | −2 | 25.2 | 21.6 | 8 |
| s017 | 0 | 2.6 | 7.6 | 9 |
| s018 | 14 | −1.5 | 3.1 | 7 |
| s023 | 26 | 34.0 | 20.3 | 4 |
| s029 | 5 | 20.5 | 19.2 | 9 |
| s031 | 15 | 11.7 | 12.9 | 7 |
| s033 | 25 | 10.9 | 13.9 | 6 |

**Supplementary Table 10.** Stability of connection selection across leave-one-out folds. Connections selected in a given fold are those reaching Pp>0.95 for the drinking reduction x time interaction in the PEB and BMR re-estimated in the ten training participants for that fold. “Identified in full sample” indicates whether the connection also reached Pp > 0.95 in the drinking-covariate model estimated in all 11 participants (Table 5).

| **From** | **To** | **Folds selected (out of 11)** | **Identified in full sample** |
|---|---|---|---|
| Amygdala | Amygdala | 11 | Yes |
| Left AI | Left AI | 11 | Yes |
| vmPFC | vmPFC | 11 | Yes |
| NAcc | Amygdala | 10 | Yes |
| Right AI | Left AI | 10 | Yes |
| Hippocampus | Hippocampus | 9 | Yes |
| vmPFC | NAcc | 7 | Yes |
| Hippocampus | Right AI | 3 | No |
| NAcc | NAcc | 2 | No |
| Right AI | Right AI | 2 | No |
| Hippocampus | Amygdala | 2 | No |
| vmPFC | Right AI | 2 | No |
| NAcc | Right AI | 1 | No |
| Left AI | Right AI | 1 | No |
| Hippocampus | vmPFC | 1 | No |

## Notes

### Clinical Trial

NCT04313712

### Author Declarations

IRB of Stanford University gave ethical approval for this work.

